# Platform Adaptive Randomised Trial for NEw and Repurposed Filovirus treatmentS (PARTNERS): protocol for a multi-country, multi-outbreak, adaptive platform randomised controlled trial

**DOI:** 10.64898/2026.12.28.26371599

**Authors:** Amanda Rojek, Joshua Fieggen, Ximena Riveros, Jepsy Yango, Alyssa Pradhan, Mary Gouws, Canita Brent, Ayesha Siddiqui, Hilde De Clerck, Rebecca Hyatt, Leon Peto, Pauline Byakika, John Amuasi, Libby Higgs, Laurens Liesenborghs, Placide Mbala, Bruno Da Costa, Jonathan Emberson, Martin Landray, Richard Haynes, Peter Horby, the PARTNERS Consortium

## Abstract

**Introduction:** Filovirus diseases, including Ebola and Marburg virus diseases, cause severe and often fatal disease. Licensed treatments exist only for Ebola virus disease, while reliable evidence for treatment of other filoviruses, including Bundibugyo virus disease, is lacking. The unpredictable timing, size and location of outbreaks complicate the conduct of clinical trials. PARTNERS (Platform Adaptive Randomised Trial for NEw and Repurposed Filovirus treatmentS) is designed to generate reliable evidence on treatments across outbreaks, viruses, and countries.

**Methods and analysis:** PARTNERS will be a multi-country, multi-outbreak, open-label, adaptive platform randomised controlled trial (RCT). A pre-approved core protocol details the overarching methods and is supplemented by virus-specific annexes, which define candidate treatments for each virus strain, and country-specific annexes, which specify local procedures and regulatory requirements. Patients of any age, including pregnant women and neonates, admitted to a treatment unit with laboratory-confirmed filovirus disease will be eligible. Using a factorial design, participants undergo independent 1:1 randomisation within eligible and available treatment domains to receive or not receive an investigational treatment in addition to usual care. The primary outcome will be all-cause mortality at 28 days after randomisation, analysed by intention-to-treat. The secondary outcome will be time to viral clearance. The trial will integrate streamlined study procedures and risk-proportionate safety reporting and monitoring. Treatment comparisons may continue across multiple small outbreaks to prevent unblinding of underpowered results.

**Ethics and dissemination:** The WHO Ethics Review Committee and relevant national ethics committees and regulatory authorities have approved the trial protocols. Findings are intended to inform national and international treatment guidelines and regulatory decisions and will be disseminated through peer-reviewed publications and engagement with affected communities.

**Registration details:** Trial registration number: ISRCTN30355388

**Strengths and limitations of this study:**

- The pre-positioned platform protocol will enable rapid activation during an outbreak and continuation of treatment comparisons across filovirus outbreaks and countries.
- Factorial randomisation will enable the simultaneous and statistically efficient evaluation of multiple investigational treatments.
- Streamlined study procedures, embedding at the point-of-care, and risk-proportionate monitoring will facilitate trial conduct in humanitarian emergencies.
- The trial will have broad eligibility, including pregnant women, neonates and children - the people most at risk of severe filovirus disease.
- Although the trial will be open-label, the primary outcome (all-cause mortality) is objective and ascertainment bias is therefore unlikely.

## Introduction

Filoviruses can cause severe, and often fatal, disease in humans. The filoviruses known to cause disease in humans include orthoebolaviruses (e.g. Ebola virus, Sudan virus and Bundibugyo virus) and orthomarburgviruses (e.g. Marburg virus) [1]. Reported case fatality rates range from 20% to over 80% [2]. Despite the substantial health and socioeconomic consequences of filovirus outbreaks, reliable evidence on effective treatments remains limited.

The unpredictable timing, location and size of outbreaks complicate the conduct of randomised clinical trials. In recent years, two monoclonal antibody (mAb) products: mAb114 (ansuvimab) and REGN-EB3 (a combination of atoltivimab, maftivimab and odesivimab) have been licensed for the treatment of Ebola virus disease (caused by Ebolavirus [EBOV]) [3], but the path to finding these treatments illustrates why generating reliable trial evidence for filovirus diseases remains difficult.

Limited randomised evidence was generated during the 2014-2016 west Africa outbreak of EBOV, despite it lasting over two years and resulting in more than 28,000 cases [4]. Only one randomised therapeutic trial was published [5]: PREVAIL II randomised patients to usual care (including favipiravir as a presumed antiviral therapy) with or without ZMapp, a monoclonal antibody cocktail [6]. The trial began enrolling patients after the peak of the outbreak and was only able to recruit 72 participants and therefore did not generate conclusive results [6]. The subsequent Pamoja Tulinde Maisha (PALM) trial, conducted during the 2018–2020 EBOV outbreak in eastern Democratic Republic of the Congo (DRC), demonstrated the superiority of the two now licensed products compared to ZMapp [7].

However, PALM did not include a usual care comparator arm, so the true benefits of these treatments are not known.

These mAb treatments target EBOV, and their efficacy cannot be extrapolated to other filoviruses, including Sudan virus (SUDV), Bundibugyo virus (BDBV) and Marburg virus (MARV). Because high viral load is strongly associated with severe disease and death [4], a variety of treatments that target viral replication are promising. These include broadly neutralising mAbs, such as MBP134, and small-molecule antivirals with activity against filoviruses, such as remdesivir [8]. The association between pro-inflammatory responses and death also suggests a potential role for host-directed therapies that modulate the immune response [9].

Generating evidence for treatments for filoviruses other than EBOV is particularly challenging, as outbreaks have historically been smaller and shorter: the 2022 SUDV outbreak in Uganda caused 164 cases and was declared over within four months [10] and the 2024 MARV outbreak in Rwanda resulted in 66 cases in under three months [11]. The last Bundibugyo outbreak occurred in August 2012, and was declared over within four months with 62 cases and 34 fatalities [12].

PARTNERS addresses these challenges through a pre-positioned, multi-country, multi-outbreak adaptive platform trial. The trial enables rapid activation and the continuation of incomplete treatment comparisons across subsequent outbreaks. Candidate treatments are prioritised through WHO-convened expert consultations and evaluated alongside usual care [13, 14].

The primary objective of PARTNERS is to determine whether each candidate treatment, added to usual care, reduces all-cause mortality at 28 days after randomisation, compared with usual care alone, in patients hospitalised with laboratory-confirmed filovirus disease. The key secondary objective will be to assess the effect of each candidate treatment on time to viral clearance.

## Methods and analysis

This protocol has been written according to the SPIRIT guidelines [15].

### Trial design

This will be a multi-country, multi-outbreak randomised adaptive platform trial of potential treatments for filovirus disease (FVD). This will include Ebola disease, Marburg disease, and unspecified and emergent filovirus diseases. Individual patients will be randomised to each treatment arm in a 1:1 ratio. The treatment comparisons included are informed by expert consultations convened by WHO [16]. If clear evidence of efficacy, futility, or a safety signal is not achieved for any of the comparisons during a given outbreak, the data will remain blinded and the protocol permits the continuation of relevant arms of the trial in future filovirus outbreaks until a clear result is achieved. A pre-positioned core protocol defines the trial methods applicable across countries and filoviruses (figure 1). Virus-specific annexes specify virus specific investigational treatments (e.g., virus-specific Mabs) and any associated procedural modifications, while country-specific annexes address national governance, ethical and regulatory requirements (e.g. changes in age of assent). A prespecified statistical analysis plan (SAP) and standard operating procedures (SOPs) supplement the protocol.

**Figure 1.**
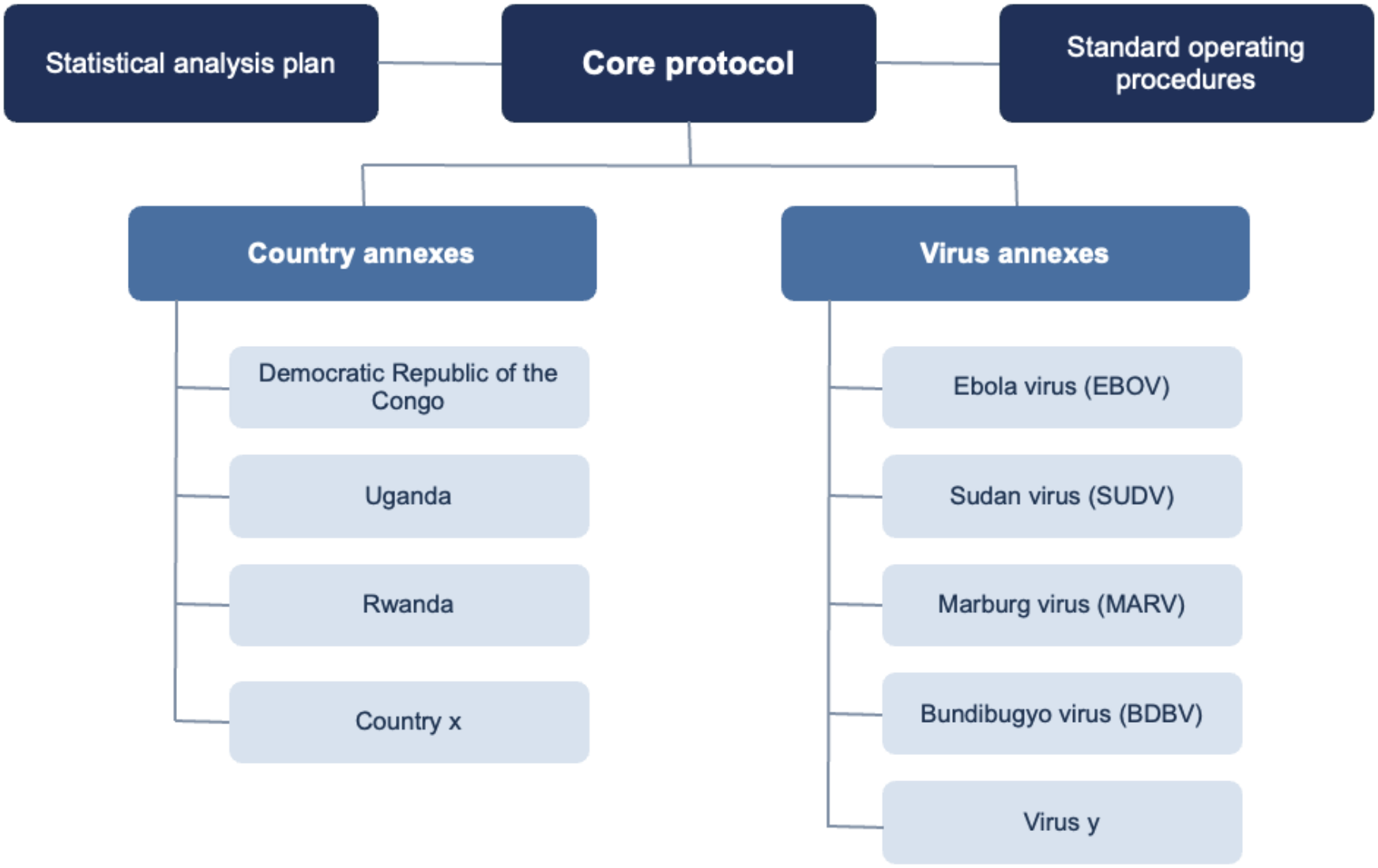
Structure of the PARTNERS trial protocol. Footnote: The core protocol sets out the methods common to all outbreaks and is supported by a statistical analysis plan and standard operating procedures. Country annexes specify national governance, ethical and
regulatory requirements; virus annexes specify the candidate treatments and any virus-specific procedures.

This manuscript describes the core platform protocol (version 8.0) and its 2026 activation for Bundibugyo virus disease. Details of the key trial documents, including a list of SOPs being used during the 2026 BDV activation in the DRC are available in supplementary file 1.

### Setting and participants

The trial is designed for activation in countries experiencing filovirus outbreaks and currently has approvals in the DRC, Uganda and Rwanda. At the time of writing (December 2026), recruitment is ongoing in the DRC during an outbreak of Bundibugyo virus disease (BVD).

Participants will be enrolled following admission to a Filovirus Treatment Unit (FTU), which are often temporary tented structures, or repurposed existing clinical facilities or hospitals. Laboratories are usually temporary.

The current (2026 BVD) recruitment setting in eastern DRC is characterised by protracted armed conflict, insecurity, logistical constraints and variable community trust in outbreak response activities. These challenges affect access to and trust in clinical facilities, the movement of personnel and supplies, the availability of laboratory services, and the acceptability of research within affected communities. The trial will accommodate these constraints through streamlined procedures, proportionate data collection and flexibility in site-level implementation.

#### Eligibility criteria

Patients will be eligible for the study if they:

- Are admitted to a hospital or treatment unit for treatment of filovirus disease;
- Have a positive *filovirus* RT-PCR (or are neonates aged seven days or younger born to a woman with acute laboratory confirmed filovirus Disease);
- Have no medical history that might, in the opinion of the attending clinician, put the patient at significant risk if enrolled in the trial; and
- Have not previously enrolled in the trial.

Participants will not undergo randomisation within a particular treatment domain if the intervention is, in the opinion of the attending clinician, clinically contraindicated, or if they have already received a treatment in that class during their current illness, or if the intervention is not available at their site. Co-enrolment in other studies will be permitted unless it compromises participant safety or the validity of either study. Prior filovirus vaccination, including receipt of investigational vaccines, or post-exposure prophylaxis, will not preclude enrolment.

#### Pregnancy, breastfeeding and children

Mortality from Ebola disease is higher in young children and pregnant people [17, 18]. Children of all ages, pregnant women and breastfeeding women will be, by default, eligible for enrolment, with intervention-specific eligibility informed by expert obstetric and teratology assessments of potential risks and benefits. The virus-specific annexes will specify any restrictions or dose modifications for pregnant, breastfeeding and paediatric participants. Clinical decisions regarding breastfeeding will be independent of trial participation.

### Intervention and comparator

All participants will receive usual care consistent with applicable national guidelines as far as practical, including fluid and electrolyte management, symptom relief, nutritional support and psychosocial care. Where effective disease-specific treatments exist, these will form part of usual care. The standard of usual care may evolve during the trial as new evidence becomes available.

The platform will accommodate up to three treatment domains: monoclonal antibodies, small-molecule virus-directed therapies and host-directed therapies. Within each domain, participants will undergo 1:1 randomisation to receive or not receive the investigational treatment in addition to usual care. The virus-specific annexes define the interventions, dosing regimens and any treatment-specific eligibility criteria.

For the 2026 activation of the trial for the BVD epidemic in the DRC, the specific randomisation domains evaluate MBP134 (monoclonal antibody) and remdesivir (antiviral), while the host-directed therapy domain is not currently active (table 1). The randomisation domains active in the Rwanda MARV outbreak (2024) are also included in table 1.

**Table 1.** Treatment domains and comparisons by outbreak, including current, past, and hypothetical examples of how virus annexes define active domains.

| **Comparison** | **DRC BDBV outbreak** | **Rwanda MARV outbreak** | **Outbreak x<br>(e.g. SUDV)** | **Outbreak y<br>(e.g. EBOV)** |
|---|---|---|---|---|
| Randomisation 1 (monoclonal antibody/ies) | MBP134 vs no investigational treatment (1:1) | MBP091 vs no investigational treatment (1:1) | Virus specific monoclonal antibody vs no investigational treatment (1:1) | Closed<sup>*</sup> |
| Randomisation 2 (antiviral) | Remdesivir vs no investigational<br>treatment (1:1) |  |  |  |
| Randomisation 3 (host directed) | Closed | Closed | Host directed therapy vs no investigational treatment (1:1) |  |

\*Licensed monoclonal antibodies form part of the usual care for EBOV; should evidence suggest equipoise about future monoclonal antibodies this arm could be open in a hypothetical EBOV outbreak
BDBV: Bundibugyo ebolavirus; MARV: Marburg virus; SUDV: Sudan ebolavirus; EBOV: Zaire ebolavirus

If one of the treatments is not available at the site or not suitable for the individual, patient randomisation may be between fewer arms. For example, if a patient has already received remdesivir as unlicensed therapy, then a patient may be randomised in the monoclonal antibody domain only.

### Outcomes

The primary outcome will be all-cause mortality at 28 days after randomisation. The secondary outcome will be time (in days) to viral clearance within 28 days, using a ranked composite outcome that accounts for deaths occurring within this period.

Documented viral clearance will be defined as the first negative (below the lower limit of quantification [LLOQ]) *filovirus* RT-PCR result from study or routine clinical samples. For participants discharged alive within 28 days without documented clearance, the discharge date will be used as a proxy (assumed viral clearance). Both definitions require no subsequent positive RT-PCR result or death within the 28-day assessment period. Treatment effects on viral clearance will be assessed using a ranked outcome, with survivors achieving viral clearance ranked most favourably (earlier clearance ranked better), followed by survivors without clearance, and then participants who die within 28 days (earlier deaths ranked worse). This approach incorporates death into the ranking rather than treating it as a censored observation, thereby reflecting the overall clinical and virological course following randomisation.

Other outcomes will include viral load, measured using RT-PCR cycle threshold (Ct) values at days 3, 5 and 10, and progression of organ dysfunction, assessed using peak alanine aminotransferase and creatinine concentrations after randomisation.

Safety outcomes will include adverse events of special interest, serious adverse events not attributable to underlying filovirus disease or pre-existing comorbidity, suspected serious adverse reactions, and maternal, pregnancy and neonatal outcomes.

### Participant timeline

The trial will embed study procedures within routine clinical workflows wherever possible to reduce the burden on clinical teams and protect staff and participant safety. Figure 2 outlines the schedule of enrolment, treatment administration, assessments and follow-up.

**Figure 2.**
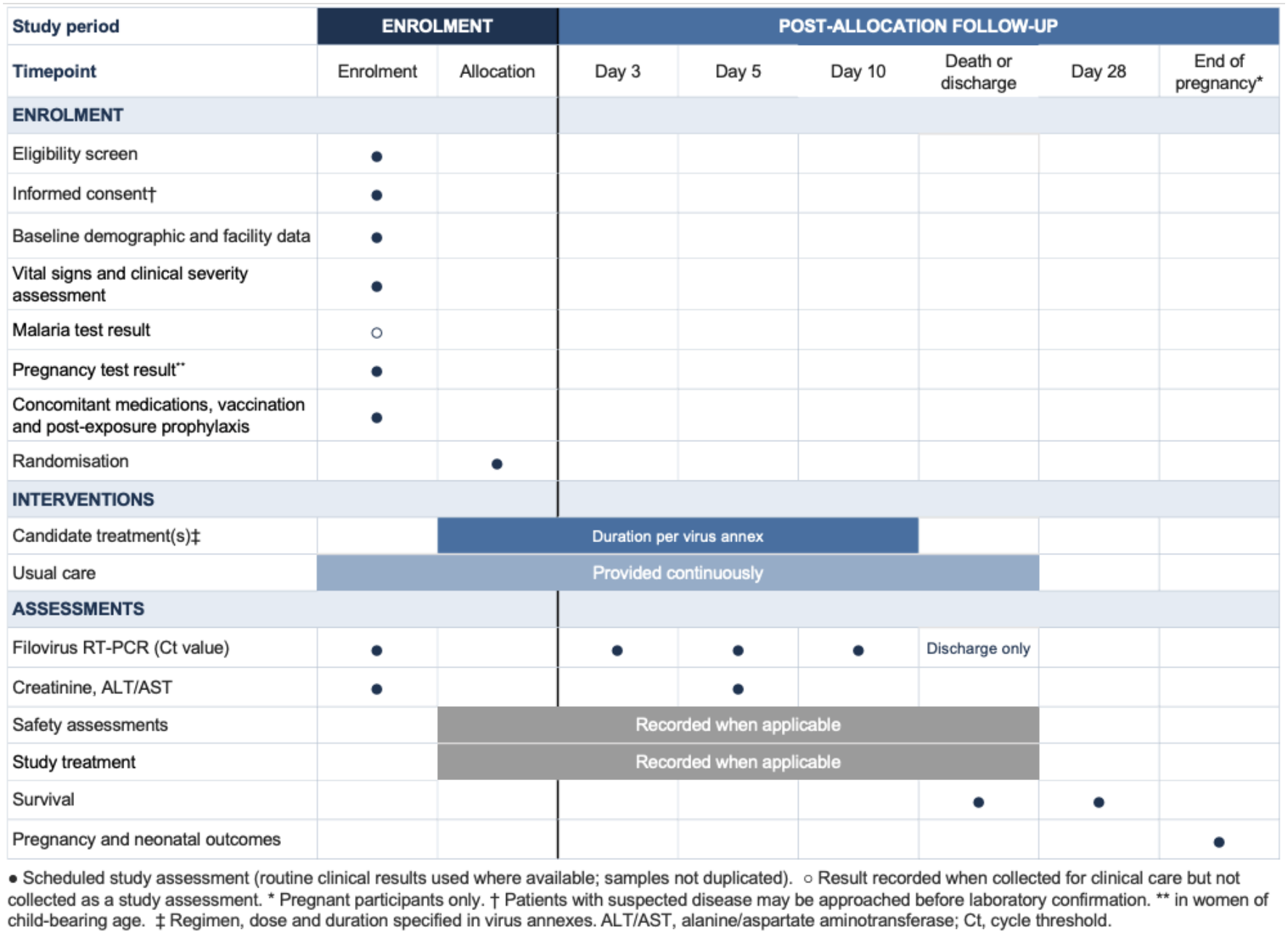
Schedule of enrolment, interventions and assessments for participants in the PARTNERS trial.

The trial team will identify potential participants from admission to an FTU, and patients may enrol at any point during their acute illness. To maximise opportunities for autonomous decision-making before clinical deterioration, the trial team may approach patients with suspected filovirus disease for informed consent before laboratory confirmation. Enrolment will follow confirmation of eligibility and informed consent.

At enrolment, the trial team will record baseline demographic and clinical characteristics, including comorbidities, timing of symptom onset and hospital admission, physiological parameters, virological and biochemical results, pregnancy status, relevant concomitant medications, vaccination and post-exposure prophylaxis history, and contraindications to study treatments. Where available, the trial team will use the most recent results obtained as part of routine clinical care.

Participants will undergo randomisation through a web-based service and receive their allocated treatments as soon as practicable thereafter, alongside usual care. The virus-specific annexes specify treatment regimens, dosing schedules and duration of therapy. Appropriately trained clinical staff will administer study treatments and monitor participants during and after infusions if necessary, in accordance with trial SOPs. Treating clinicians may modify infusion rates or discontinue study treatments in the participant’s best interests without requiring withdrawal from other aspects of the trial.

Scheduled virological assessments will occur at randomisation (study day 1) and on days 3, 5 and 10, with biochemical assessments of kidney and liver function at baseline and on day 5. The trial team will record additional virological results obtained for clinical indications, study treatment administration and relevant safety outcomes throughout follow-up.

Follow-up will continue until death, hospital discharge or study day 28, irrespective of whether participants complete their allocated treatment regimen. Follow-up data will include vital and hospitalisation status, virological results, usual or disease-directed treatments, and relevant safety outcomes. The trial team will attempt post-discharge follow-up at day 28, although unsuccessful contact is not considered a protocol deviation and participants discharged alive prior to the end of study day 28 will be assumed to be alive at the end of study day 28.

Participants who are pregnant at enrolment will, where possible, be followed until the conclusion of pregnancy to ascertain maternal, pregnancy and neonatal outcomes.

### Sample size

No maximum sample size is specified. The larger the number randomised, the more accurate and informative the results will be and, over time, the more potential treatments can be assessed. The numbers required will be influenced by many factors, including the case fatality; the speed of presentation to, and diagnosis at, a clinical facility; changes in usual care; and how much the proportional reduction in mortality differs between better-prognosis and worse-prognosis patients.

Ideally, each comparison should be sufficiently large to provide good power (e.g. 90% power to achieve 2P=0.01) to detect a proportional reduction in mortality of at least one third. This may require randomisation of several hundred patients in each comparison. For example, if mortality in the reference arm was 50%, randomisation of around 520 participants in a single comparison would give more than 90% power at 2P=0.01 to detect a proportional reduction in mortality of one-third and more than 80% power at 2P=0.05 to detect a smaller (but still useful) reduction in mortality of one-quarter.

Throughout the trial, the Trial Steering Committee (TSC), blind to information about the effects of ongoing treatment comparisons, will monitor event rates (both overall and by groups with different prognoses) to determine whether, in its view, sufficient participants have been randomised in each comparison. For instance, if the blinded mortality rate turns out to be much lower than anticipated, then the TSC may decide to increase the number of patients to achieve the desired power to detect a mortality risk reduction of one third. At the end of an outbreak, for each comparison the TSC may elect to: (a) close it and report the unblinded results; or (b) pause it (remaining blind to the results) with a view to re-opening it in the case of a new outbreak.

### Recruitment

Recruitment will occur at participating FTUs during active outbreaks. Sites will be selected in collaboration with national investigators and outbreak response authorities, considering epidemiology, clinical capacity, operational feasibility and security. Potentially eligible patients will be identified through routine clinical admissions. Recruitment activities will be supported by locally led community engagement and participant and family liaison.

### Randomisation

Randomisation will be undertaken centrally using a secure web-based service, with independent 1:1 allocation within each eligible treatment domain. Using a factorial design, participants will undergo simultaneous, independent randomisation across up to three treatment domains: monoclonal antibodies, small-molecule virus-directed therapies and host-directed therapies. Within each domain, participants will be allocated in a 1:1 ratio to usual care plus the investigational treatment or usual care without the investigational treatment. The active treatment domains and specific investigational agents depend on the causative filovirus and are specified in the virus-specific protocol annexes.

Wherever possible, randomisation will use minimisation to balance key baseline prognostic factors, including age and viral load, with a 10% stochastic element. The randomisation algorithm will be preprogrammed into the electronic platform and operates independently of site staff. Allocation remains concealed until all required eligibility and baseline information has been submitted to the central randomisation system and the participant has been randomised. Where internet connectivity is limited, site staff may communicate with designated remote trial personnel to facilitate remote electronic randomisation and telephone transmission of the treatment allocation.

### Blinding

The trial will be open-label, with participants and treating clinicians aware of individual treatment allocations. Access to unblinded interim comparative analyses will be restricted to the independent Data Monitoring Committee (DMC) and designated personnel responsible for preparing these analyses.

### Data collection and management

Trial data will be recorded using electronic case report forms and stored in secure central databases, with role-based access and audit trails (supplementary file 2). The trial prioritises the timely and complete collection of data critical to participant safety and the assessment of treatment effects. The trial database will be informed by Quality by Design principles and enables automated protection against physiologically or otherwise implausible data, automatic flagging of unusual responses, and automatic completeness checks. Where paper source documents are used within high-risk clinical areas (from which no paper can exit), these will be photographed using digital photography that will be used as the source data.

Patient assessment and data collection will be performed by healthcare staff at the FTU. Any protocol deviations or violations will be recorded per protocol.

Data will be held on central databases on secure cloud servers. All data access will be controlled by unique usernames and passwords, and any changes to data will require the user to enter their username and password as an electronic signature. Staff will have access restricted to the functionality and data that are appropriate for their role in the study.

### Statistical methods

#### Main analysis approach

Each treatment comparison will be based on “intention-to-treat” analyses.

The primary analyses will involve pairwise comparisons between the active ‘experimental’ and ‘reference’ arms as follows:

- Effect of monoclonal antibody: monoclonal vs. no additional treatment.
- Effect of antiviral: antiviral vs. no additional treatment.
- Effect of host-directed therapy: host-directed therapy vs. no additional treatment.

Logistic regression adjusted for key baseline prognostic factors (including the minimisation factors) will be used to estimate the conditional odds ratio for 28-day mortality for each treatment group relative to its control, together with its nominal 95% confidence interval. Logistic regression (based on vital status at Day 28, regardless of the time to death within this 28-day range) will be used in preference to Cox regression because the latter might give undue weight to the exact times of death of the very poor-prognosis patients (thereby giving inadequate weight to the death or survival of the better-prognosis patients). For the primary analysis, participants discharged alive before the end of day 28 will be assumed to have survived to the end of day 28 unless information to the contrary is available. This approach reflects the clinical criteria for discharge following recovery from acute filovirus disease and the operational challenges of systematic post-discharge follow-up during outbreaks.

For the secondary objective of assessing the effects of each treatment on viral clearance within 28 days, the Wilcoxon rank-sum test will be used to compare ranked outcomes, with earlier viral clearance ranked more favourably among survivors and deaths assigned the worst ranks (earlier deaths ranked worse than later deaths).The treatment effect will be estimated using the win difference derived from the Wilcoxon rank-sum statistic and reported with its associated 95% confidence interval. Viraemia data will be collected at baseline, and where possible, at approximately days 3, 5 and 10. Patients who are discharged from inpatient care but without an available *filovirus* RT-PCR test result will be assumed to have *filovirus* RNA <LLOQ on their day of discharge (unless in a particular case there is good evidence to the contrary).

For each treatment, the main comparisons will ignore any other treatments that the patient may have been randomised to receive in a factorial manner, or any other treatments the patient may have received as part of their routine care.

##### Management of control groups

Each treatment comparison will include only concurrently randomised participants for whom the investigational treatment was available and clinically appropriate at the time of randomisation. If an effective treatment becomes available routinely during an outbreak, then it will become part of usual care which all participants would ideally receive.

##### Adjustment for baseline characteristics

The regression analyses described above will adjust for key prognostic markers recorded at baseline (age, RT-PCR Ct value, country of recruitment, virus type, time since symptom onset) as well as allocations within other active treatment domains. This adjustment provides a safeguard against the impact that any chance imbalances in their frequencies between randomised groups may have on the randomised comparisons.

##### Subgroup analyses

Prespecified subgroup analyses of treatment effects on the primary and secondary outcome will assess heterogeneity (or, for age, linear trends) according to viral species, age, sex, baseline viral load, symptom duration, vaccination status, post-exposure prophylaxis status, and allocation within other treatment domains. Further exploratory subgroup analyses by baseline disease severity and organ dysfunction will also be conducted. The SAP specifies subgroup definitions and analytical methods (see supplementary appendix).

##### Multiplicity adjustment

Because each treatment domain addresses a separate treatment comparison and regulatory question, no formal multiplicity adjustment is planned across treatment domains.

For each treatment domain, the critical p-value for the final analysis of the primary outcome will be adjusted to account for the number and actual information fractions of unblinded interim efficacy analyses reviewed by the DMC, to preserve an overall two-sided type I error rate of 5%. The method of calculation is described in the SAP.

##### Handling of missing and incomplete data

The study protocol and procedures have been designed to minimise loss to follow-up, with the primary outcome requiring ascertainment only of vital status at the end of study day 28. However, should there be any missing data in the primary or secondary outcome, sensitivity analyses will be conducted to investigate the impact on the primary and secondary outcomes of plausible assumptions about the nature of any missing outcome data, including best-case and worst-case assumptions and, where appropriate, ‘tipping point’ and multiple-imputation approaches.

### Monitoring

#### Safety reporting

The trial will adopt a risk-proportionate approach to safety reporting, recognising the high frequency of clinical deterioration and organ dysfunction associated with acute filovirus disease. Safety data collection will focus on events that are informative for the evaluation of investigational treatments, including adverse events of special interest (AESIs), serious adverse events (SAEs) not attributable to underlying filovirus disease or pre-existing comorbidity, and suspected serious adverse reactions (SSARs).

AESIs include infusion-related reactions, with additional treatment-specific events defined in the virus-specific annexes. The trial will capture mortality through the primary outcome rather than duplicating reporting of disease-related deaths as SAEs. Pregnancy and neonatal outcomes will also be recorded.

Site investigators will report safety events to the Central Coordinating Office which assess reports for expectedness and coordinate expedited reporting of suspected unexpected serious adverse reactions (SUSARs) in accordance with regulatory requirements. The independent DMC will review accumulating safety data.

#### Data monitoring committee

During the study, interim analyses of all study data will be supplied in strict confidence to the independent Data Monitoring Committee (DMC). Planned interim analyses will initially occur after approximately every 100 patient enrolments but the DMC will request such analyses at a frequency relevant to the emerging data from this and other studies. Further details of the roles and responsibilities of the DMC are described in a trial DMC Charter (available in supplementary file 3).

The DMC will independently evaluate these analyses and any other information considered relevant. The DMC will determine if, in their view, the randomised comparisons in the study have provided evidence on mortality that is strong enough (with a range of uncertainty around the results that is narrow enough) to affect national and global treatment strategies. In such a circumstance, the DMC will inform the TSC, who will determine subsequent trial actions. Further details about interim analyses, including guidelines for early stopping or modification, are presented in the SAP.

#### Trial monitoring

The trial will adopt a risk-proportionate monitoring strategy consistent with trial guidelines and Quality by Design principles [19, 20], focusing on factors critical to participant safety and the reliability of trial results. Monitoring will comprise central review of trial databases to assess data completeness, consistency and protocol compliance, supplemented by targeted statistical monitoring to identify potential data quality issues and atypical patterns across sites. Site monitoring visits will be conducted in accordance with trial SOPs, with their frequency and scope informed by recruitment activity, identified risks and findings from central monitoring. Remote monitoring may replace or supplement on-site visits where insecurity, accessibility (e.g. impassable roads) or other operational constraints limit physical access to trial sites. Monitoring and associated remedial actions will prioritise issues with the potential to materially affect participant safety or the validity of trial findings, while minimising the operational burden on clinical and research teams.

### Patient and public involvement

Due to the challenging operating environment of this trial, patient and public involvement and engagement (PPIE) activities will be substantive and guided by a dedicated PPIE strategy.

Community advisory panels will contribute to trial design and implementation, including the development and review of the protocol, participant-facing materials, informed consent processes and public communications. Community field officers will support participant and family liaison at trial sites, facilitate communication between research teams and affected communities, and identify and respond to emerging concerns. Community listening forums will provide opportunities for bidirectional dialogue, including identifying barriers to participation, addressing misconceptions and informing adaptations to trial procedures. Where feasible, the trial will employ members of affected communities and filovirus disease survivors as part of the research team. PPIE activities and their influence on trial design and implementation will be systematically documented using a Public Involvement in Research Impact Toolkit (PRIT) tracker [21]. Engagement activities, participant-facing materials and communications will adhere to the ISARIC/WHO Global Outbreak Alert and Response Network (GOARN) guidelines for addressing stigma during infectious disease outbreaks [22].

## Ethics and Dissemination

### Ethical approval

The trial will be conducted in accordance with the principles of ICH Good Clinical Practice (E6(R3)) and WHO guidance for best practices for clinical trials (2024) [19, 20]. The core protocol and annexes have been approved by the WHO Ethics Review Committee and by the ethics committees and regulatory authorities of each participating country. All amendments, including the addition or removal of treatment comparisons and updates to consent materials will be approved by the relevant ethics committees and regulatory authorities before they are implemented. Informed consent will be received from each participant before enrolment. Where participants lack capacity, consent may be obtained from a legally designated or culturally acceptable representative in accordance with country-specific requirements, including witnessed telephone consent where appropriate. Where national regulations permit and no representative is available, an independent clinician may act as the legally designated representative. Participants who subsequently regain capacity will receive information about the trial and their rights. For children, consent will be obtained from a parent or guardian, with assent sought where appropriate. Consent materials are available in relevant local languages.

To protect patient confidentiality, each patient will be pseudoanonymised by assignment of a unique patient identification number that will be used throughout the trial. This number will be assigned and managed securely by the Central Coordinating Office.

### Dissemination

The trial will place particular emphasis on dissemination of findings to participants, their families and affected communities through accessible and culturally appropriate channels, including community advisory panels, community forums and public media.

Results will be shared with WHO, ministries of health and regulatory authorities to inform national and global treatment guidelines and regulatory decisions. Results will be published in open-access peer-reviewed journals and presented at local and international conferences.

## Discussion

PARTNERS will provide a model for conducting rigorous RCTs at the point of care in complex health emergencies. It will be the first RCT for filovirus treatments with a ‘usual care’ control group. PARTNERS will incorporate methodological and operational design modifications to enable recruitment in temporary facilities during public health emergencies. These include the trial’s pre-positioned platform structure, integration with routine clinical care, streamlined study procedures and risk-proportionate approach to data collection, safety reporting and monitoring.

A central principle of PARTNERS is that scientific rigour and operational simplicity are complementary rather than competing objectives [23]. The trial will apply Quality by Design principles, consistent with the Principles of Good Clinical Trials and ICH Good Clinical Practice E6(R3) [20], to prioritise factors that materially affect participant safety and the reliability of trial findings. The protocol focuses on a clinically meaningful and objective primary outcome, broad eligibility criteria, targeted safety reporting, and a limited set of assessments that align with routine clinical care. By embedding research within existing clinical workflows, the trial aims to minimise duplication, reduce opportunities for error and enable clinical teams to deliver research without compromising their wider responsibilities to patients. Streamlining, for example, includes using clinically collected samples rather than duplicating them and minimising paperwork in the ‘high infection risk’ clinical area. The benefits are in improving risk proportionality in terms of team member exposure to ‘high infection risk’ areas, reducing logistics burdens, and maximising enrolment with a limited number of research staff.

Risk proportionality is particularly important for this trial. The risks faced by patients with filovirus disease are very large (i.e. death) and many of the additional risks posed by the trial are relatively small in comparison (e.g. administration of a drug licensed for other indications with good safety data) – it is this *additional* risk that the trial procedures need to be proportionate to. Filovirus treatment units frequently operate under considerable resource constraints, with healthcare workers facing substantial occupational infection risks, demanding working conditions and, in some settings, threats to their physical security.

Extensive data collection, additional biological sampling and resource-intensive monitoring procedures may therefore introduce risks without materially improving the reliability of trial findings. PARTNERS explicitly considers these trade-offs, prioritising the collection of data essential to evaluating treatment effects and safety, and adopting a risk-proportionate approach to trial monitoring and oversight. The objective is not to apply a lower standard of research in emergency settings, but to direct resources towards the activities that contribute most meaningfully to research quality.

The trial will also consider risk in the context of the underlying disease and available treatment options. For patients with a life-threatening infection for which no proven disease-specific treatment exists, the risks associated with investigational therapies must be considered alongside the risks of untreated disease and the consequences of continued therapeutic uncertainty. Broad eligibility criteria, including the default inclusion of pregnant women, children and neonates, reflect the importance of generating evidence that is applicable to the populations affected by filovirus disease. Substantive PPIE, national research leadership and flexibility in country-specific implementation aim to ensure that the trial remains responsive to the priorities and concerns of affected communities.

The multi-country, multi-outbreak platform design addresses a further limitation of conventional outbreak research: the reliance on individual outbreaks to generate conclusive evidence. Pre-positioning protocols, regulatory approvals, governance structures and operational systems between outbreaks aims to reduce delays in trial activation. The ability to continue incomplete treatment comparisons across outbreaks, together with the statistical efficiencies of factorial randomisation, maximises the scientific value of each enrolment. This approach recognises research preparedness as a continuous activity rather than a time-limited component of an outbreak response, but this is dependent on sustained inter-outbreak funding.

Several limitations warrant consideration. The open-label design may influence clinical management, although the use of all-cause mortality as the primary outcome mitigates important risks of ascertainment bias. Operational constraints may limit the completeness of laboratory assessments and post-discharge follow-up. Furthermore, the accumulation of evidence across outbreaks introduces potential heterogeneity in patient populations, viral characteristics and standards of usual care. The trial seeks to address these challenges through concurrent randomised comparisons, adjustment for key prognostic factors, larger sample size and prespecified statistical analyses. Nevertheless, the size and duration of outbreaks, access to affected populations and availability of investigational treatments will ultimately determine the precision of treatment effect estimates.

The methodological and operational features of PARTNERS may have broader applicability to clinical trials conducted during health emergencies and in resource-constrained settings, particularly where integration with routine clinical care is necessary to achieve reliable evidence generation. The first results from PARTNERS are anticipated in 2027.

## Supporting information

Supplement_SPIRIT_checklist

## Data Availability

All data produced in the present study are available upon reasonable request to the authors

## Trial status

Recruitment for the current Bundibugyo virus disease activation commenced in the Democratic Republic of the Congo on 2 July 2026, under core protocol version 6.0, DRC country annex version 1.1 and BDBV virus annex version 6.0.

Core protocol version 7.0, dated 1 June 2026, and subsequently core protocol version 8.0, dated 5 August 2026, introduced modifications to the schedule of assessments and duration of follow-up to simplify trial operations in response to logistical challenges encountered during the outbreak response. Recruitment is ongoing at the time of manuscript submission.

## Ethical approval

The core protocol and annexes have been approved by the WHO Ethics Review Committee and by the ethics committees and regulatory authorities of each participating country. In the Democratic Republic of the Congo (DRC), approvals have been granted by the Ethics Committee of the University of Kinshasa School of Public Health, the Autorité Congolaise de Réglementation Pharmaceutique (ACOREP) and the Médecins Sans Frontières (MSF) Ethics Review Board. In Uganda, approvals have been granted by the Mbarara University of Science and Technology (MUST) Research Ethics Committee and the Uganda National Council for Science and Technology (UNCST).

## Trial website

https://partnerstrial.ndm.ox.ac.uk/

## Open Science and Declarations

Authorship was based on contributions to protocol conception, design and writing; implementation-informed protocol adaptations; and/or drafting of the article.

Amanda Rojek, Joshua Fieggen Richard Haynes and Peter Horby contributed to protocol conception, design and writing, implementation-informed adaptations and drafting of the article. Leon Peto, Bruno Da Costa, Jonathan Emberson, and Martin Landray contributed to protocol conception, design and writing. Ximena Riveros, Jepsy Yango, Canita Brent, Hilde De Clerk, Rebecca Hyatt, Pauline Byakika, John Amuasi, Libby Higgs, Laurens Liesenborghs and Placide Mbala contributed to implementation-informed protocol adaptations. Alyssa Pradhan, Mary Gouws and Ayesha Siddiqui contributed to drafting the article. All authors critically reviewed and approved the final manuscript and agreed to be accountable for the work.

### Provenance and peer review

Not commissioned; externally peer reviewed. Patient consent for publication: Not applicable

