## Supplement_SPIRIT_checklist for "Platform Adaptive Randomised Trial for NEw and Repurposed Filovirus treatmentS (PARTNERS): protocol for a multi-country, multi-outbreak, adaptive platform randomised controlled trial"

**Research Checklist. SPIRIT 2025 checklist**

*Checklist adapted from the SPIRIT 2025 statement (Chan A-W, Boutron I, Hopewell S, et al. BMJ 2025;389:e081477). Page numbers refer to the submitted manuscript.*

| **Section/topic** | **No** | **SPIRIT 2025 checklist item** | **Where reported in manuscript** | **Page** |
| --- | --- | --- | --- | --- |
| **Administrative information** | | | | |
| **Title and structured summary** | 1a | Title stating the trial design, population, and interventions, with identification as a protocol | Title |  |
|  | 1b | Structured summary of trial design and methods, including items from the World Health Organization Trial Registration Data Set | Abstract; Supplementary file [WHO TRDS table] |  |
| **Protocol version** | 2 | Version date and identifier | Methods: Trial design (protocol version); version history in full protocol on trial website |  |
| **Roles and responsibilities** | 3a | Names, affiliations, and roles of protocol contributors | Title page; Author contributions |  |
|  | 3b | Name and contact information for the trial sponsor | Ethics and dissemination: Partnership and roles |  |
|  | 3c | Role of trial sponsor and funders in design, conduct, analysis, and reporting of trial; including any authority over these activities | Partnership and roles; Funding statement |  |
|  | 3d | Composition, roles, and responsibilities of the coordinating site, steering committee, endpoint adjudication committee, data management team, and other individuals or groups overseeing the trial, if applicable | Partnership and roles; Monitoring: Data monitoring committee |  |
| **Open science** | | | | |
| **Trial registration** | 4 | Name of trial registry, identifying number (with URL), and date of registration | Abstract; Ethics and dissemination: Trial registration |  |
| **Protocol and statistical analysis plan** | 5 | Where the trial protocol and statistical analysis plan can be accessed | Statistical methods; Supplementary materials |  |
| **Data sharing** | 6 | Where and how the individual de-identified participant data (including data dictionary), statistical code, and any other materials will be accessible | Data availability statement |  |
| **Funding and conflicts of interest** | 7a | Sources of funding and other support (e.g., supply of drugs) | Funding statement; Partnership and roles (donated study treatments) |  |
|  | 7b | Financial and other conflicts of interest for principal investigators and steering committee members | Competing interests |  |
| **Dissemination policy** | 8 | Plans to communicate trial results to participants, healthcare professionals, the public, and other relevant groups | Ethics and dissemination: Dissemination |  |
| **Introduction** | | | | |
| **Background and rationale** | 9a | Scientific background and rationale, including summary of relevant studies (published and unpublished) examining benefits and harms for each intervention | Introduction; Table 1 |  |
|  | 9b | Explanation for choice of comparator | Introduction |  |
| **Objectives** | 10 | Specific objectives related to benefits and harms | Introduction (final paragraph) |  |
| **Methods: Patient and public involvement, trial design** | | | | |
| **Patient and public involvement** | 11 | Details of, or plans for, patient or public involvement in the design, conduct, and reporting of the trial | Methods: Patient and public involvement |  |
| **Trial design** | 12 | Description of trial design including type of trial, allocation ratio, and framework | Methods: Trial design; Figures 1 and 2 |  |
| **Methods: Participants, interventions, and outcomes** | | | | |
| **Trial setting** | 13 | Settings and locations where the trial will be conducted | Methods: Population and setting |  |
| **Eligibility criteria** | 14a | Eligibility criteria for participants | Methods: Eligibility criteria |  |
|  | 14b | If applicable, eligibility criteria for sites and for individuals who will deliver the interventions | Methods: Recruitment (site selection) |  |
| **Intervention and comparator** | 15a | Intervention and comparator with sufficient details to allow replication, including how, when, and by whom they will be administered | Methods: Interventions and comparator; Table 1; virus-specific annexes |  |
|  | 15b | Criteria for discontinuing or modifying allocated intervention/comparator for a trial participant | Methods: Interventions and comparator |  |
|  | 15c | Strategies to improve adherence to intervention/comparator protocols, if applicable, and any procedures for monitoring adherence | Not applicable: treatments given by clinical staff to inpatients; administration recorded (Figure 3) |  |
|  | 15d | Concomitant care that is permitted or prohibited during the trial | Methods: Interventions and comparator (usual care); Eligibility criteria |  |
| **Outcomes** | 16 | Primary and secondary outcomes, including the specific measurement variable, analysis metric, method of aggregation, and time point for each outcome | Methods: Outcomes; Table 2 |  |
| **Harms** | 17 | How harms are defined and will be assessed | Methods: Harms |  |
| **Participant timeline** | 18 | Time schedule of enrolment, interventions, assessments, and visits for participants | Methods: Participant timeline; Figure 3 |  |
| **Sample size** | 19 | How sample size was determined, including all assumptions supporting the sample size calculation | Methods: Sample size |  |
| **Recruitment** | 20 | Strategies for achieving adequate participant enrolment to reach target sample size | Methods: Recruitment |  |
| **Methods: Assignment of interventions** | | | | |
| **Randomisation: sequence generation** | 21a | Who will generate the random allocation sequence and the method used | Methods: Randomisation |  |
|  | 21b | Type of randomisation and details of any factors for stratification | Methods: Randomisation (minimisation factors) |  |
| **Allocation concealment mechanism** | 22 | Mechanism used to implement the random allocation sequence, describing any steps to conceal the sequence until interventions are assigned | Methods: Randomisation |  |
| **Implementation** | 23 | Whether the personnel who will enrol and those who will assign participants to the interventions will have access to the random allocation sequence | Methods: Randomisation |  |
| **Blinding** | 24a | Who will be blinded after assignment to interventions | Methods: Blinding (open-label) |  |
|  | 24b | If blinded, how blinding will be achieved and description of the similarity of interventions | Not applicable (open-label) |  |
|  | 24c | If blinded, circumstances under which unblinding is permissible | Not applicable (open-label) |  |
| **Methods: Data collection, management, and analysis** | | | | |
| **Data collection methods** | 25a | Plans for assessment and collection of trial data, including processes to promote data quality, and reference to where data collection forms can be accessed | Methods: Data collection and management; Supplementary file (eCRF) |  |
|  | 25b | Plans to promote participant retention and complete follow-up | Methods: Participant timeline (follow-up) |  |
| **Data management** | 26 | Plans for data entry, coding, security, and storage, including processes to promote data quality | Methods: Data collection and management |  |
| **Statistical methods** | 27a | Statistical methods used to compare groups for primary and secondary outcomes, including harms | Methods: Statistical methods |  |
|  | 27b | Definition of who will be included in each analysis, and in which group | Statistical methods: Main analysis; Management of control groups |  |
|  | 27c | How missing data will be handled in the analysis | Statistical methods: Main analysis |  |
|  | 27d | Methods for any additional analyses (e.g., subgroup and sensitivity analyses) | Statistical methods: Subgroup analyses; Supplementary file (SAP) |  |
| **Methods: Monitoring** | | | | |
| **Data monitoring committee** | 28a | Composition of the data monitoring committee; summary of its role and reporting structure; independence; and where further details of its charter can be found | Monitoring: Data monitoring committee |  |
|  | 28b | Explanation of any interim analyses and stopping guidelines, including who will have access to interim results and make the final decision to terminate the trial | Monitoring: Data monitoring committee |  |
| **Trial monitoring** | 29 | Frequency and procedures for monitoring trial conduct | Monitoring: Trial monitoring |  |
| **Ethics** | | | | |
| **Research ethics approval** | 30 | Plans for seeking research ethics committee/institutional review board approval | Ethics and dissemination: Ethical considerations |  |
| **Protocol amendments** | 31 | Plans for communicating important protocol modifications to relevant parties | Ethics and dissemination: Ethical considerations |  |
| **Consent or assent** | 32a | Who will obtain informed consent or assent from potential trial participants or authorised proxies, and how | Ethics and dissemination: Ethical considerations; Participant timeline |  |
|  | 32b | Additional consent provisions for collection and use of participant data and biological specimens in ancillary studies, if applicable | Ethics and dissemination: Ethical considerations |  |
| **Confidentiality** | 33 | How personal information about potential and enrolled participants will be collected, shared, and maintained | Ethics and dissemination: Ethical considerations; Data management |  |
| **Ancillary and post-trial care** | 34 | Plans or arrangements for ancillary and post-trial care, and for compensation to those who suffer harm from trial participation | Ethics and dissemination: Ethical considerations |  |
