## Supplement1 for "Platform Adaptive Randomised Trial for NEw and Repurposed Filovirus treatmentS (PARTNERS): protocol for a multi-country, multi-outbreak, adaptive platform randomised controlled trial"

**Supplementary File 1**

Platform Adaptive Randomised Trial for NEw and Repurposed Filovirus treatmentS (PARTNERS): protocol for a multi-country, multi-outbreak adaptive platform randomised controlled trial

| **Contents** | **Page number** |
| --- | --- |
| Solidarity PARTNERS Randomisation domains from the 2024 Rwanda Marburg outbreak | 2 |
| List of trial documents on the website   - Core Trial protocol - Virus and country annexes - PPIE Strategy - Participant Information Sheets and Informed Consent | 3 |
| List of standard operating procedures (SOPs) active in the 2026 Bundibugyo virus outbreak | 4 |

**Supplementary Table S1.** Treatment domains and comparisons active during the 2024 Marburg virus disease outbreak in Rwanda

| Domain | Randomisation |
| --- | --- |
| Randomisation 1: Monoclonal antibody | MBP091 (Marburg virus-specific monoclonal antibody) vs usual care alone |
| Randomisation 2: Antiviral | Remdesivir vs usual care alone |
| Randomisation 3: Host-directed | Not active |

**Supplementary Table 2.** List of relevant trial documents which are publicly available at [https://partnerstrial.ndm.ox.ac.uk](https://partnerstrial.ndm.ox.ac.uk/).

Versions current at the time of submission (December 2026) are listed below. Please refer to the trial website for the most recent versions.

| **Document** | **Version** | **Link** |
| --- | --- | --- |
| Core trial protocol | v8.0, 5 August 2026 | <https://partnerstrial.ndm.ox.ac.uk/files/trial-protocol-annexes/partners_protocol_english_8-0-05aug2026-signed.pdf> |
| Bundibugyo virus annex | v7.0, 1 June 2026 | <https://partnerstrial.ndm.ox.ac.uk/files/trial-protocol-annexes/partners_bdbv_annex_v7-0_01june2026.pdf> |
| Country annex: Democratic Republic of the Congo | v1.2, 1 June 2026 | <https://partnerstrial.ndm.ox.ac.uk/files/trial-protocol-annexes/partners_drc-annexev1-2-june-01-2026.pdf> |
| Country annex: Uganda | v1.1, 1 June 2026 | <https://partnerstrial.ndm.ox.ac.uk/files/trial-protocol-annexes/uganda-partners-country-annexe_v1-1-june-01-2026.pdf> |
| Patient and Public Involvement and Engagement strategy | V3.0 24 July 2026 | <https://partnerstrial.ndm.ox.ac.uk/files/ppie-strategy/ppie-strategy-v3.pdf> |
| Participant Information Sheets and Informed consent forms | V2.0 30 July 2026 | Adult, DRC, English: <https://partnerstrial.ndm.ox.ac.uk/files/consent-forms-pis-icf/partners-drc-bdbv-adult-icf-pis-eng-v2-0-30jul2026.pdf>  Parent and Guardian, DRC, English:  <https://partnerstrial.ndm.ox.ac.uk/files/consent-forms-pis-icf/partners-drc-bdbv-parent-guardian-icf-pis-eng-v2-0-30jul2026.pdf> |

**Supplementary Table 3.** PARTNERS trial Standard Operating Procedures (SOPs) currently active as of December 2026.

All SOPs are bilingual: English and French appear side by side in a single document. SOPs are available from the trial team on request.

| **SOP** | **Version (date)** | **Description** |
| --- | --- | --- |
| **Trial set-up and site conduct** |  |  |
| Site Management | 1.1 (06 Aug 2026) | Daily organisation of trial sites, so that patients are correctly identified, enrolled and managed and trial operations are maintained. |
| Staff Training | 1.1 (04 Aug 2026) | Training required for all study staff to ensure staff safety, patient safety and correct trial conduct. |
| Monitoring | 1.0 (25 May 2026) | Procedures and extent of trial monitoring activities by designated personnel. |
| **Recruitment, consent and randomisation** |  |  |
| Informed Consent | 1.1 (17 Aug 2026) | Obtaining and documenting informed consent, including proxy consent for patients unable to consent. |
| Screening, Enrolment and Requesting Randomisation | 1.1 (04 Aug 2026) | Identifying eligible patients, recording screening and enrolment, assigning participant IDs and requesting randomisation. |
| Randomisation | 1.0 (09 Jun 2026) | Secure, controlled execution and documentation of randomisation to protect allocation integrity. |
| **Investigational medicinal products (IMPs)** |  |  |
| MBP134 Administration and Handling | 1.2 (17 Aug 2026) | Dose calculation, safe preparation and administration of MBP134. |
| Remdesivir Administration and Handling | 1.3 (17 Aug 2026) | Accountability, storage, dose calculation, preparation, administration and disposal of remdesivir. |
| Transfer and Management of IMPs | 1.0 (25 May 2026) | Safe transfer, storage, stock documentation and tracking of IMPs. |
| DRC IMP Movement | 1.0 (11 Jun 2026) | Receipt, transport, cold-chain storage, distribution and chain of custody of MBP134 and remdesivir in the DRC. |
| **Safety** |  |  |
| Reporting of Adverse Events | 1.2 (06 Aug 2026) | Capturing, reviewing and reporting adverse events in line with national and international requirements. |
| Anaphylaxis | 1.1 (04 Aug 2026) | Rapid identification and treatment of anaphylaxis following IMP administration. |
| Pregnancy Identification, Reporting and Follow-up | 1.2 (27 Nov 2026) | Identifying pregnancy at baseline, recording pregnancy outcomes and pregnancy-related follow-up. |
| **Data and follow-up** |  |  |
| Data Entry (OpenClinica eCRF) | 1.2 (17 Aug 2026) | Secure, delegated access to the trial database and correct data entry by study staff. |
| Transfer of Study Documents out of the High-Risk Zone | 1.1 (04 Aug 2026) | Photographic transfer of study documents out of the high-risk (red) zone. |
| Patient Outcomes and Follow-up | 1.2 (17 Aug 2026) | Standardised follow-up at death or discharge, day 28, and pregnancy outcome where applicable. |
| Protocol Deviations and Violations | 1.1 (17 Aug 2026) | Identifying and managing protocol deviations, violations and serious breaches. |
| **Laboratory** |  |  |
| Biological Samples | 1.0 (13 Aug 2026) | Receipt, registration, verification, traceability and storage of trial biological samples under GCLP. |
