## Supplement2 for "Platform Adaptive Randomised Trial for NEw and Repurposed Filovirus treatmentS (PARTNERS): protocol for a multi-country, multi-outbreak, adaptive platform randomised controlled trial"

### Supplementary File 2

Platform Adaptive Randomised Trial for NEw and Repurposed Filovirus treatmentS (PARTNERS): protocol for a multi-country, multi-outbreak adaptive platform randomised controlled trial

#### Electronic case report forms

| Contents |
| --- |
| Entry form (version 3, 10 December 2026) |
| Baseline form (version 1, 29 June 2026) |
| Outcomes form (version 4, 23 September 2026) |

| | |
| --- | --- |
| Study Name | PARTNERS |
| Study OID | S_PA(PROD) |
| Event Name | Enrolment Day 1 |
| Event OID | SE_PAD01 |
| Event Type | Visit Based (Non-repeating) |
| Form Name | Entry |
| Form OID | F_PAEN |
| Form Version | 3 |
| Form Version Publish Date | 10-Dec-2026 |

### Entry

#### Site details

| Site ID | Site name | Country code |
| --- | --- | --- |

#### Consent

**Has the patient, or their legal representative, provided written informed consent to be included in the study?** *

- ○ Yes
- ○ No

**STOP you must have written informed consent for this participant to be included before you proceed.**

#### » Eligibility

**What is the date of consent?**

....................

**Who provided consent?**

- ○ Patient
- ○ Patient's next of kin
- ○ Independent doctor

**Did the patient or their legal representative agree that the study team could contact them in the future about additional follow-up or other Ebola-related research studies?**

- ○ Yes, agrees to future contact
- ○ No, does not wish to be contacted in the future

**Has this patient been enrolled in this protocol previously?**

- ○ No, this is a new patient
- ○ Yes, this patient was enrolled previously

**STOP. This patient does not meet the eligibility criteria and cannot be enrolled.**

....................

**What disease does the patient have?** *

- ○ Bundibugyo
- ○ Ebola Zaire
- ○ Sudan
- ○ Marburg

**Does the patient have PCR confirmation of filovirus disease?**

- ○ Yes
- ○ Newborn 7 days or younger born to woman with acute laboratory-confirmed filovirus disease
- ○ No

**What is the mother's PARTNERS ID number if known?**
*(6 digits)*

....................

### STOP. This patient does not meet the eligibility criteria and cannot be enrolled.

**What is the Ct value of the first positive PCR?**

**Tick if not available**

- ○ Yes

**What date was the first positive PCR sample taken?**

**Has this patient received PEP for this filovirus infection?** *

- ○ No
- ○ Yes, and agents known
- ○ Yes, in a blinded clinical trial (agents not known)
- ○ Unknown

**Has this patient received remdesivir treatment for this filovirus illness?** *

- ○ No, was not treated previously with remdesivir
- ○ Yes, was treated previously with remdesivir

**Has this patient received monoclonal antibody treatment for this filovirus illness?** *

*Treatment not PEP*

- ○ No, was not treated previously with monoclonal antibody
- ○ Yes, MBP134
- ○ Yes, other

**What was the name of the monoclonal antibody?**

**Are the following treatments suitable for this patient?**

Small-molecule antiviral domain (Part A)

| | Yes | No |
|---|---|---|
| **Remdesivir** | ○ | ○ |

Monoclonal antibody domain (Part B)

| | Yes | No |
| --- | --- | --- |
| **MBP134** | ○ | ○ |
| **Other MAb** | ○ | ○ |

**Are the following treatments available and feasible to give at the treatment unit?**

Small-molecule antiviral domain (Part A)

| | Yes | No |
| --- | --- | --- |
| **Remdesivir** | ○ | ○ |

Monoclonal antibody domain (Part B)

| | Yes | No |
| --- | --- | --- |
| **MBP134** | ○ | ○ |
| **Other MAb** | ○ | ○ |

**Sex at birth** *

○ Male
○ Female
○ Not specified

| **Is the patient's date of birth known?** * | **Date of birth** | **Age** | **If the date of birth is unknown, what is the estimated age (years)?** |
| --- | --- | --- | --- |
| ○ Yes<br>○ No | | | |

| | |
| --- | --- |
| **Months** | **Age (years)** |

**Is the patient known to be pregnant?**

- ○ Yes
- ○ No (pregnancy test done OR no child-bearing potential)
- ○ No (pregnancy test not done, or recent miscarriage)

#### Randomisation

| | |
| --- | --- |
| **Date of randomisation** | **Time of randomisation**<br>*(hh:mm)* |
| **Allocation Part A** | |
| **Allocation Part B** | |

#### Treatment availability

##### » Small-molecule antiviral domain (Part A)

| | | |
| --- | --- | --- |
| **Treatment ratios** | **Treatments available in trial** | **Treatments available at site** |

##### » Monoclonal antibody domain (Part B)

| | | |
| --- | --- | --- |
| **Treatment ratios** | **Treatments available in trial** | **Treatments available at site** |

##### » Protocol

| |
| --- |
| **Protocol version** |

| | |
| --- | --- |
| Study Name | PARTNERS |
| Study OID | S_PA(PROD) |
| Event Name | Enrolment Day 1 |
| Event OID | SE_PAD01 |
| Event Type | Visit Based (Non-repeating) |
| Form Name | Baseline |
| Form OID | F_PABL |
| Form Version | 1 |
| Form Version Publish Date | 29-Jun-2026 |

### Collect baseline information

#### Epidemiology

**What was the result of the malaria test on admission?** *

- ○ Positive
- ○ Negative
- ○ Not done
- ○ Unknown

**What was the internal positive control value for filovirus PCR?** *

..........

**Tick if not available** *

- ○ Not available

**How many weeks gestation at the time of randomisation?**

..........

**Is the patient breastfeeding?**

- ○ Yes
- ○ No
- ○ Unknown

**Is the patient a healthcare worker?**

- ○ Yes
- ○ No
- ○ Unknown

**Was the exposure a known needlestick injury?**

- ○ Yes
- ○ No
- ○ Unknown

**Has the patient had any symptoms associated with this illness?** *

- ○ Yes
- ○ No

**On what date did the first/earliest symptom start?**

..........

**Admission date to this facility** *

**Did the patient transfer from another facility?** *

- ○ Yes, other facility is another study site
- ○ Yes, other facility is not another study site
- ○ No
- ○ Not known

##### Please check if participant is a duplicate randomisation

**What is the name of the transfer facility?** *

**On what date was the patient admitted to the transfer facility?** *

**Previous facility admission date unknown** *

- ○ Yes

#### Admission vital signs

**Weight in kg** *

**Temperature (degrees Celsius)** *

**Heart rate (beats per minute)** *

##### WARNING please check temperature value entered

##### WARNING please check heart rate value entered

**Systolic blood pressure (mmHg)** *

**Respiratory rate (breaths per minute)** *

**Oxygen saturation (percent)** *

##### WARNING please check systolic blood pressure value entered

##### WARNING please check value entered

**Was the oxygen saturation measured while on supplemental oxygen?** *

- ○ Yes
- ○ No
- ○ Unknown

**Glasgow Coma Scale (3–15)**

..........

**Level of consciousness (AVPU)**

- ○ Alert
- ○ Responds to verbal stimulus
- ○ Responds to painful stimulus
- ○ Unresponsive

**Capillary refill time (in seconds)** *

- ○ Under 2 seconds
- ○ 3–4 seconds
- ○ More than 4 seconds

#### Current medical conditions

| | Yes | No | Unknown |
|---|---|---|---|
| **HIV/AIDS** * | ○ | ○ | ○ |
| **Active tuberculosis** * | ○ | ○ | ○ |
| **Diabetes** * | ○ | ○ | ○ |
| **Moderate to severe liver disease** * | ○ | ○ | ○ |
| **Chronic kidney disease** * | ○ | ○ | ○ |
| **Severe malnutrition** * | ○ | ○ | ○ |
| **Other immune system compromise** * | ○ | ○ | ○ |

**Previous filovirus infection** *

- ○ No
- ○ Ebola Zaire
- ○ Ebola Sudan
- ○ Ebola Bundibugyo
- ○ Marburg disease
- ○ Unknown

**Has the patient been vaccinated for prevention (not PEP) of filovirus disease?** *

- ○ Yes
- ○ No
- ○ Unknown

| **What was the name of the Ebola/Marburg vaccine?** * | **What was the date of the first Ebola/Marburg vaccine dose?** * |
| --- | --- |

#### Post-exposure prophylaxis

**Has this patient received IV remdesivir (or placebo) PEP?** *

- ○ Yes
- ○ No
- ○ Unknown

**Has this patient received oral obeldesivir (or placebo) PEP?** *

- ○ Yes
- ○ No
- ○ Unknown

**Has this patient received monoclonal antibody (or placebo) PEP?** *

- ○ No
- ○ MBP134
- ○ Other
- ○ Unknown

**Name of monoclonal antibody**

..........

**If in a trial of PEP, what is the patient's PEP trial identification number?** *

..........

**Tick if not known** *

- ○ Not known

**Date last PEP dose received** *

..........

**Duration of PEP (days)** *

..........

#### Medications at time of admission

**Is the patient receiving antimalarials?** *

- ○ None
- ○ Artesunate-amodiaquine
- ○ Artermether-lumefantrine
- ○ Other
- ○ Unknown

**Specify other antimalarial**

..........

**Is the patient receiving antiviral medications outside of the study drugs?** *

*This includes antiretrovirals*

- ○ Yes
- ○ No
- ○ Unknown

| | |
| --- | --- |
| Study Name | PARTNERS |
| Study OID | S_PA(PROD) |
| Event Name | Outcomes |
| Event OID | SE_PAOUT |
| Event Type | Visit Based (Non-repeating) |
| Form Name | Outcomes |
| Form OID | F_PAOUT |
| Form Version | 4 |
| Form Version Publish Date | 23-Sep-2026 |

### Outcomes

**Date form completed**

#### Complete once at discharge, transfer, death or day 28, whichever occurs first

**What is the outcome for this patient?** *

- ○ Discharged alive, expected to survive
- ○ Hospitalised (remains in hospital at 28 days from enrolment)
- ○ Transferred to another facility where outcome is unknown
- ○ Died
- ○ Outcome unknown

**What was the date of discharge?**

**Why is the patient hospitalized?**

- ○ Ongoing health needs due to Ebola Disease
- ○ Ongoing health needs NOT related to Ebola Disease
- ○ Medically fit but remains in hospital for other reason (e.g. awaiting suitable care in community)

**What was the date of transfer?**

**What is the name of the transfer facility?**

**What date did the patient die?**

**What was the patient's cause of death?**

- ○ Ebola Disease or complication
- ○ Clear unrelated cause of death
- ○ Unknown

**Please provide details of the cause of death**

**Does the patient think she is pregnant?** *

- ○ No
- ○ Yes – speak with site PI to follow up

---

**Remdesivir**

---

**Did the patient receive remdesivir during this hospital admission after randomisation?** *

- ○ Yes
- ○ No

---

**How many doses of remdesivir did the patient receive?** *

○ 1 ○ 2 ○ 3 ○ 4 ○ 5 ○ 6 ○ 7 ○ 8 ○ 9 ○ 10

---

**Why were fewer than 10 days of remdesivir given?** *

- ☐ Death
- ☐ Discharge
- ☐ Infusion reaction
- ☐ Operational difficulty
- ☐ Other

---

**How many infusion related reactions to remdesivir occurred?** *

○ 0 ○ 1 ○ 2 ○ 3 ○ 4 ○ 5 ○ 6 ○ 7 ○ 8 ○ 9 ○ 10

---

**What was the most severe status of the infusion related reaction (IRR) to remdesivir?**

- ○ Mild (no treatment required)
- ○ Moderate (treated with hydrocortisone/antihistamine)
- ○ Severe (required adrenaline)

---

#### If Moderate or Severe, complete the SAE form

**MBP134**

**Did the patient receive an MBP134 infusion during this hospital admission after randomisation?** *

- ○ None
- ○ Complete dose
- ○ Partial dose

**Did an infusion related reaction to MBP134 occur?** *

- ○ Yes
- ○ No

**What was the most severe status of the infusion related reaction (IRR) to MBP134?**

- ○ Mild (no treatment required)
- ○ Moderate (treated with hydrocortisone/antihistamine)
- ○ Severe (required adrenaline)

#### If Moderate or Severe, complete the SAE form

**Other treatments**

**Did the patient receive any of these other treatments during their admission?** *

- ☐ None
- ☐ Corticosteroids
- ☐ Antiviral medications (other than study drug)
- ☐ Experimental treatment for Ebola Disease
- ☐ Vaccine for Ebola Disease
- ☐ Hydroxychloroquine/chloroquine

**Which other antivirals did the patient receive?** *

**What was the name of the treatment or trial?** *

**What was the name of the vaccine?** *

**Did the patient receive any advanced supportive care during their admission?** *

- ☐ None
- ☐ Oxygen therapy (nasal, mask)
- ☐ NIV (CPAP, BIPAP)
- ☐ IMV (Intubation)
- ☐ Renal Replacement Therapy
- ☐ Inotropes/Vasopressors
- ☐ Blood products
