## Supplement3 for "Platform Adaptive Randomised Trial for NEw and Repurposed Filovirus treatmentS (PARTNERS): protocol for a multi-country, multi-outbreak, adaptive platform randomised controlled trial"

### Supplementary File 3

Platform Adaptive Randomised Trial for NEw and Repurposed Filovirus treatmentS (PARTNERS): protocol for a multi-country, multi-outbreak adaptive platform randomised controlled trial

#### Data Monitoring Committee Charter

Version 3.0, 30 September 2026

### PARTNERS – <u>P</u>latform <u>A</u>daptive <u>R</u>andomised <u>T</u>rial for <u>Ne</u>w and <u>R</u>epurposed Ebola Treatment<u>s</u> (PARTNERS)

### Data Monitoring Committee Charter

---

Version 3.0, Effective 30 September 2026

#### Table of Contents



**1 STUDY DETAILS ... 3**

**2 BACKGROUND ... 3**

**3 ROLES AND RESPONSIBILITIES ... 3**

**4 APPOINTMENT AND MEMBERSHIP ... 4**

- 4.1 DMC Members ... 4
- 4.2 Ad Hoc DMC Advisors ... 4
- 4.3 Modifications to DMC Membership ... 5
- 4.4 Conflicts of Interest ... 5

**5 REVIEW OF EMERGING INFORMATION ... 5**

- 5.1 Frequency of reviews ... 5
- 5.2 Guidelines for recommending changes to the protocol ... 5
- 5.3 Ad Hoc Review of Suspected Serious Adverse Reactions ... 6
- 5.4 Review of Information from External Sources ... 6
- 5.5 Decision making ... 7

**6 PUBLICATIONS ... 7**

**7 INDEMNITY ... 7**

**8 CONDUCT OF MEETINGS ... 7**

- 8.1 Agenda ... 7
- 8.2 Minutes and Archiving ... 8
- 8.3 Communication of DMC Meeting outcome ... 8

**9 APPENDIX: KEY CONTACT DETAILS [CONFIDENTIAL]** ERROR! BOOKMARK NOT DEFINED.

- 9.1 Data Monitoring Committee ... **Error! Bookmark not defined.**
- 9.2 Steering Committee ... **Error! Bookmark not defined.**
- 9.3 Signatures ... 8

### Version History

| Version | Date | Summary |
| --- | --- | --- |
| 1.0 | 10 April 2025 | Reviewed and Approved by DMC |
| 2.0 | 13 July 2026 | Addition of new members to the DMC (Graeme Meintjes)<br>Helen Rees confirmed as chair<br>Addition of national representatives |
| 3.0 | 30 September 2026 | Change to 5.2 following FDA and EMA feedback on trial Statistical Analysis Plan |

### 1 Study Details

| | |
|---|---|
| Title: | PARTNERS |
| Trial registration: | ISRCTN30355388 |
| Sponsor: | World Health Organization |
| International Chief Investigator: | Peter Horby |
| Sponsors Representative: | Elizabeth Higgs |

### 2 Background

Several possible treatments for filovirus diseases have been trialled in recent years. The interventions identified as potentially beneficial in *EBOV* were monoclonal antibodies that are specific for *EBOV.* These monoclonal antibodies are not expected to neutralise other filoviruses such as Sudan Ebolavirus and Marburg virus. A World Health Organization (WHO) expert group convened to discuss a range of potential host and pathogen directed therapies has advocated for assessment of potential filovirus disease therapeutics in a randomised controlled clinical trial. If clear evidence of efficacy, futility, or a safety signal are not achieved for any of the comparisons during a particular filovirus disease outbreak, the protocol permits the continuation of relevant arms of the trial in future filovirus disease outbreaks until a clear outcome is achieved.

The PARTNERS trial is a platform, open-label, randomized trial enrolling patients with laboratory confirmed filovirus disease. In a factorial design, eligible patients are randomly allocated in one or more treatment domains, currently (a) small molecule antiviral (e.g. Remdesivir vs. no additional treatment), (b) monoclonal antibody (e.g. monoclonal vs. no additional treatment) and (c) host-directed therapy (e.g. low-dose corticosteroids vs. no additional treatment). The active comparisons will be different depending on virus, and may adapt with time, depending on the particular filovirus and emerging safety and efficacy data for promising treatments. The primary outcome is mortality up to 28 days after randomisation.

The current version of the protocol, and active domains for a given virus subtype, are available at partnerstrial.ndm.ox.ac.uk

This document describes the roles and responsibilities of the independent Data Monitoring Committee (DMC) and provides guidelines for their decision-making.

### 3 Roles and Responsibilities

The independent DMC will act in an advisory capacity to the Chief Investigator and the Trial Steering Committee (TSC). Responsibilities of the DMC are:

(i) to provide independent oversight of the safety of trial participants; and

(ii) to make recommendations to the Chief Investigator and the TSC about continuation, termination or other modifications to the trial protocol based on their unblinded review of the study clinical outcome data.

The DMC will function independently of all other individuals and bodies associated with the PARTNERS trial, including the Investigators, the TSC, and the Sponsor.

### 4 Appointment and Membership

#### 4.1 DMC Members

On the invitation of the Chief Investigator, the following have agreed to serve as members of the DMC:

| Name | Role | Location | Expertise |
| --- | --- | --- | --- |
| **Helen Rees** | **Chair** | **University of Witwatersrand** | **Global Health, Ethics, Regulatory Science, Vaccines** |
| **Rob Fowler** | **Member** | **Sunnybrook Research Institute** | **Critical Care Medicine, Global Health, Infectious Diseases** |
| **Dave De Mets** | **Member** | **University of Wisconsin-Madison** | **Biostatistics, DMCs, Trial Methodology** |
| **Ibrahim Abubakar** | **Member** | **University College London** | **Epidemiology, Public Health, Infectious Disease** |
| **Graeme Meintjes** | **Member** | **University of Cape Town** | **Infectious Disease, DMCs** |

Professor John Emberson is the statistician to the DMC. He will be responsible for providing the unblinded report to the DMC and for drafting the minutes of its meetings.

#### 4.2 National Representatives

Given the multinational nature of the PARTNERS trial, additional National Representatives may be appointed from participating countries to serve as full voting members of the Data Monitoring Committee (DMC). This approach is intended to maximise national representation and ensure that the DMC benefits from local clinical, regulatory and operational expertise, while maintaining a proportionate and effective committee structure.

National Representatives will participate only when the trial is actively enrolling participants, or when outcome data are accruing, in their country. This balance is to maximise local representation but ensuring the committee structure remains efficient and manageable in the context of a trial that may operate in multiple countries over an extended period.

National Representatives will have the same voting rights, responsibilities, and obligations regarding confidentiality, conflicts of interest, and the handling of unblinded information as all other DMC members.

During the expansion of the trial, these members will be appointed at the invitation of the Chief Investigator and DMC Chair, and their delegation added as an annexe to this charter.

| Name | Role | Location | Expertise |
| --- | --- | --- | --- |
| **Vincent Mutabazi** | **Member, Rwanda** | **Rwandan Biomedical Centre** | **Medical Doctor and Epidemiologist** |
| **Thierry Kalonji** | **Member, DRC** | **National VHF control program** | **Clinical research and public health** |

#### 4.3 Ad Hoc DMC Advisors

If required by the DMC Chair, after discussion with other members of the DMC, experts in a particular field (e.g. paediatrics, obstetrics) may be asked to provide additional advice in confidence on specific aspects of the unblinded data. Not only would the content of such discussions with DMC Advisors be confidential, but every effort should be made to ensure that the fact that their advice has been sought also remains confidential.

#### 4.4 Modifications to DMC Membership

Further DMC Members may be appointed if members resign or are unable to attend for a prolonged period (e.g. because of illness), or at the request of the DMC Chair. All such appointments must be agreed by the Chief Investigator.

The Chief Investigator and the Chair of the DMC may remove members if they are unable to fulfil their obligations as outlined in this charter.

#### 4.5 Conflicts of Interest

The DMC Members and Advisors must not otherwise be involved in the conduct of the PARTNERS trial and must have no significant financial or other conflicts of interest with the Sponsor. In particular, no DMC Member or Advisor should have a financial investment in the manufacturers of any of the study treatments that would result in questions regarding his/her independence.

All DMC Members and Advisors should disclose any conflict of interest to the DMC Chair at the start of each meeting. Members with a conflict relevant to a particular discussion may be asked by the Chair to withdraw from that item and not participate in the recommendation.

### 5 Review of emerging information

#### 5.1 Frequency of reviews

During the study, unblinded interim analyses of all study data will be supplied in strict confidence to the independent DMC. The DMC will request such analyses at a frequency relevant to the emerging data from this and other studies (this would typically be every 2-4 months during periods in which the study is accruing data, and less frequently when there are no active outbreaks). Additional meetings of the DMC may be called at any time by the Chair (e.g. based on SSAR reports) or at the request of the Principal Investigators.

#### 5.2 Guidelines for recommending changes to the protocol

At each review, the DMC will independently evaluate the study data and any other information considered relevant. The DMC will consider the evolving benefit–risk profile of each intervention, taking account of efficacy, safety, external evidence and the quality and completeness of available data.

The DMC is expected to advise the Chief Investigator and Chair of the TSC if, in the view of the DMC, there is compelling evidence of hazard that seems likely to outweigh any potential benefit (either overall or in a particular subgroup of patients).

Regarding assessment for efficacy, the Data Monitoring Committee will determine if the randomised comparisons in the study have provided evidence on mortality that is strong enough (with a range of uncertainty around the results that is narrow enough) to affect national and global treatment strategies. The DMC will advise the Trial Steering Committee if, in its view, the randomized comparisons in the study provide “proof beyond reasonable doubt” that one of the study treatments reduces the primary outcome of mortality. In making this determination, the DMC would be expected to consider both the results for the overall population and for important subgroups of patients (see section 3.1.3 of the protocol). Appropriate criteria of proof beyond reasonable doubt cannot be specified precisely, but in general a benefit of at least 3 standard errors in an interim analysis on the primary outcome would be needed to justify halting the study prematurely for efficacy. In addition, clear evidence (e.g. $2P<0.01$) of benefit should be present in subgroups defined by the factorial randomised allocation. If, in the view of the DMC, the evidence is not sufficiently convincing to affect national and global treatment strategies, then it would not be expected to recommend stopping the trial for efficacy. In the circumstance of an assessment of efficacy, the DMC will inform the TSC who may make the results available to the public and amend the trial arms accordingly.

No formal futility stopping guidelines are specified. However, the DMC will review the accumulating evidence to assess whether, for each treatment, the trial is likely to be capable of demonstrating a clinically important benefit if continued as planned. Such considerations will include considerations of the observed mortality rates, the evolving epidemiological situation, the size and precision of the currently estimated treatment effects, conditional power analyses, and whether there is specific interest in the combination of the treatment with any other ongoing comparisons. If conditional power analyses are used, a non-binding threshold of 20% would be recommended to the DMC. Any recommendation to modify or stop the trial on grounds of futility would be based on the DMC's overall judgement of the available evidence rather than any pre-specified statistical criterion.

Unless advised otherwise by the DMC, the TSC, study staff, investigators, study participants, funders and other partners will remain blind to the interim results on study outcomes until 28 days after the last patient has been randomised to the particular intervention arm being considered.

#### 5.3 Ad Hoc Review of Suspected Serious Adverse Reactions

Individual unblinded reports of each Suspected Serious Adverse Reaction (SSAR) will be provided to the DMC Chair by Central Coordinating Office clinicians or the Principal Investigator. These may be provided at the time of the next meeting, or sooner if deemed clinically necessary.

#### 5.4 Review of Information from External Sources

During the PARTNERS trial, there may be new information pertaining to the safety and efficacy of the study treatments, including results from other trials of similar or related treatments. The Chief Investigator will review any such information and make a written assessment for consideration by the DMC of whether, in its view: (i) any changes should be made to the trial protocol; and/or (ii) further information should be provided to investigators.

It may be desirable during the PARTNERS trial to combine, compare, or link its results with those of other ongoing trials (e.g vaccine or post-exposure prophylaxis studies). If the DMC Chair wishes the interim data from PARTNERS to be shared with another trial they will first discuss this with the TSC

Chair and Chief Investigator. Any sharing of data will be done in a way which minimises any risk to the integrity of this trial.

#### 5.5 Decision making

In general, DMC decisions should be made by consensus, but where this is not possible, decisions will require a simple majority of the voting members of the DMC present at the meeting. For the avoidance of doubt, the PARTNERS statisticians and any ad hoc advisors are non-voting.

A quorum shall consist of the Chair (or nominated deputy) and at least two other voting members.

### 6 Urgent Recommendations

Where participant safety requires urgent action, the DMC Chair may provide recommendations to the Chief Investigator and Sponsor outside scheduled meetings. Any such decisions would be discussed with the full committee at the next scheduled meeting (which may be expedited if required).

### 7 Publications

The Central Coordinating Office will be responsible for drafting the main reports from the study and for review of any other reports. DMC Members will be given the opportunity to provide comments on the main results manuscript prior to its submission for publication.

### 8 Indemnity

The World Health Organization will indemnify the DMC members against any claims or legal actions for performing the role outlined in the DMC Charter. The details of the indemnity will be outlined in detail in the agreements between the World Health Organization and the DMC Members (or their institution).

### 9 Conduct of meetings

#### 9.1 Agenda

| Session | Present | Content |
| --- | --- | --- |
| **Open*** | DMC members<br>DMC statistician<br>Chief Investigator<br>Study statisticians | Chief Investigator to report on:<br>• Data quality, and completeness of follow-up and adjudication<br>• Any relevant new external evidence (especially results from other relevant ongoing trials)<br>• Any proposals for changes in the study protocol |
| **Closed** | DMC members<br>DMC statisticians | • DMC Chair to review conflict of interest statements from all DMC members<br>• DMC statistician to report on unblinded data<br>• DMC to formulate recommendations |

| | | |
|---|---|---|
| **Open*** | DMC members<br>DMC statistician<br>Chief Investigator<br>Study statisticians | • Principal Investigators to clarify any issues raised<br>• Discussion of any action items<br>• Set date of next meeting |

* No unblinded information is to be presented or discussed during the Open sessions.

#### 9.2 Minutes and Archiving

Unless otherwise determined by the DMC Chair, minutes for the Open and Closed sessions will be taken by the DMC Statistician. The DMC Chair will be responsible for the accuracy of the minutes, and for their secure storage until the end of the trial.

Meeting documents (including closed session minutes) will only be distributed by secure means (e.g. encrypted and password-protected electronic files). These will remain confidential until the end of the trial, at which time they will be archived by the Sponsor and may be made available for public scrutiny (e.g. by regulatory authorities). Any hard copy meeting documents or closed session minutes must be disposed of securely after each meeting.

#### 9.3 Communication of DMC Meeting outcome

Within 1 week after each meeting, the DMC Chair will provide the Chief Investigator with a letter stating the general outcome of the meeting and any recommendations. For example, this letter may simply contain the statement that the trial should continue as planned and give the planned date for the next DMC meeting. Unless indicated otherwise by the DMC Chair, this letter will not be considered confidential.

### 10 Signatures

| Role | Name | Signature |
|---|---|---|
| **Chair** | **Helen Rees** | VHRees |
| **Member** | **Rob Fowler** | [illegible] |
| **Member** | **Dave De Mets** | David L DeMets<br>David L DeMets (Oct 2, 2026 09:15:02 CDT) |
| **Member** | **Ibrahim Abubakar** | Ibrahim Abubakar<br>Ibrahim Abubakar (Oct 2, 2026 09:26:38 GMT+1) |
| **Member** | **Graeme Meintjes** | Graeme Meintjes<br>Graeme Meintjes (Oct 9, 2026 21:51:10 GMT+2) |
| **Member, DRC** | **Thierry Kalonji** | [illegible]<br>Thierry Kalonji (Oct 6, 2026 22:22:21 GMT+2) |
| **Statistician** | **Jonathan Emberson** | Jonathan Emberson<br>Jonathan Emberson (Oct 2, 2026 08:59:44 GMT+1) |
