## Supplement4 for "Platform Adaptive Randomised Trial for NEw and Repurposed Filovirus treatmentS (PARTNERS): protocol for a multi-country, multi-outbreak, adaptive platform randomised controlled trial"

---

---

#### Statistical Analysis Plan

#### Version 3.2

### Table of Contents



**1 VERSION HISTORY ... 3**

**2 TRIAL REGISTRATION DETAILS ... 5**

**3 INTRODUCTION ... 6**

- 3.1 STUDY DESIGN ... 6
- 3.2 STUDY OBJECTIVES ... 6

**4 DEFINITIONS FOR EFFICACY AND SAFETY ENDPOINTS ... 7**

- 4.1 ESTIMANDS ... 7
- 4.2 HYPOTHESES ... 7
- 4.3 PRIMARY EFFICACY ASSESSMENT ... 7
- 4.4 TREATMENT COMBINATION ASSESSMENTS ... 7
- 4.5 SECONDARY EFFICACY ASSESSMENT ... 8
  - 4.5.1 Definition of viral clearance ... 8
  - 4.5.2 Ranking of outcomes for the assessment of viral clearance ... 8
- 4.6 OTHER EFFICACY ASSESSMENTS ... 9
- 4.7 FURTHER EXPLORATORY ASSESSMENTS ... 9
- 4.8 CLINICAL SAFETY ASSESSMENTS ... 10

**5 ANALYSIS SETS FOR EFFICACY AND SAFETY ANALYSES ... 10**

**6 ASCERTAINMENT AND ADJUDICATION OF STUDY ENDPOINTS ... 10**

- 6.1 ASCERTAINMENT OF INFORMATION ... 10
- 6.2 ADJUDICATION ... 10

**7 STATISTICAL METHODOLOGY FOR EFFICACY AND SAFETY ANALYSES ... 10**

- 7.1 METHODS OF ANALYSIS ... 11
- 7.2 MANAGEMENT OF CONTROL GROUPS ... 12
  - 7.2.1 Combination therapy considerations ... 12
- 7.3 ADJUSTMENT FOR BASELINE CHARACTERISTICS ... 12
- 7.4 MULTIPLICITY ADJUSTMENTS ... 13
- 7.5 SUBGROUP ANALYSES AND TESTS FOR HETEROGENEITY OR TREND ... 13
- 7.6 HANDLING OF MISSING AND INCOMPLETE DATA ... 13
- 7.7 SENSITIVITY ANALYSES ... 14

**8 PLANNED INTERIM ANALYSIS ... 14**

- 8.1 GUIDELINES FOR EARLY STOPPING OR MODIFICATION OF THE TRIAL ... 15
- 8.2 BLINDED REASSESSMENT OF SAMPLE SIZE ... 16
  - 8.2.1 Sample size considerations for combination therapy ... 17

**9 ADDITIONAL ASSESSMENTS REQUESTED BY REGULATORY AGENCIES ... 17**

**10 REFERENCES ... 19**

**11 APPENDIX A: DETAILS OF RANDOMISATION ALGORITHM ... 20**

**12 APPENDIX B: CRITICAL P-VALUES FOR FINAL ANALYSES ... 20**

### 1 Version History

| | | |
|---|---|---|
| 1.0 | Initial version drafted by JRE, RH, PH, AR. | 5 June 2026 |
| 1.1 | Section 8.1 modified to include description of futility (JRE) | 12 June 2026 |
| 2.0 | Revised following review by EMA (JRE, PH, RH, AR) | 25 June 2026 |
| 2.1 | Revised following call with EMA (JRE, PH, RH, AR, ML) | 06 August 2026 |
| 2.2 | Modified to include second monoclonal (JRE, PH, RH, AR, ML) | 24 August 2026 |
| 3.0 | Modified following FDA and EMA feedback (PH, AR, RH, BDC) | 30 September 2026 |
| 3.1 | Modified following further FDA feedback (PH, AR, RH, BDC) | 08 November 2026 |
| 3.2 | Clarification of endpoint definitions, statistical analysis methods and calculation of final significance thresholds (BDC, RH, PH, AR) | 21 December 2026 |

### Signatures

<table>
<tr><td>Blinded Statistician</td><td>Bruno da Costa</td><td>Signed by:<br>Bruno da Costa<br>Signer Name: Bruno da Costa<br>Signing Reason: I approve this document<br>Signing Time: 24-Dec-2026 | 02:04:49 PST<br>24-Dec-2026 | 02:05:27 PST<br>1C26965E7C1C494CA34091FAC29CB54D</td></tr>
<tr><td>Principal Investigator</td><td>Richard Haynes</td><td>Signed by:<br>Richard Haynes<br>Signer Name: Richard Haynes<br>Signing Reason: I approve this document<br>Signing Time: 24-Dec-2026 | 09:29:06 GMT<br>24-Dec-2026 | 09:29:12 GMT<br>F7C93CAA71FB4462BC6127C4D44F4707</td></tr>
<tr><td>Principal Investigator</td><td>Amanda Rojek</td><td>Signed by:<br>Amanda Rojek<br>Signer Name: Amanda Rojek<br>Signing Reason: I approve this document<br>Signing Time: 24-Dec-2026 | 11:18:28 GMT<br>24-Dec-2026 | 11:18:34 GMT<br>D406D52478AB456BB0BE459A14A575C0</td></tr>
<tr><td>Chief Coordinating Investigator</td><td>Peter Horby</td><td>Signed by:<br>Peter Horby<br>Signer Name: Peter Horby<br>Signing Reason: I approve this document<br>Signing Time: 24-Dec-2026 | 11:06:54 GMT<br>24-Dec-2026 | 11:07:00 GMT<br>30C54CC9FF3A4FB79B7818E1A84FC6F3</td></tr>
</table>

### 2 Trial registration details

| | |
| --- | --- |
| Trial registration number: | ISRCTN30355388 |
| Sponsor: | World Health Organization |
| Central Coordinating Office | University of Oxford, United Kingdom |
| Funder: | FCDO, Wellcome Trust, UKRI, Gates Foundation |

### 3 Introduction

This Statistical Analysis Plan describes the strategy, rationale and statistical methods that will guide assessment of the clinical efficacy and safety of investigational therapies evaluated within the PARTNERS platform trial.

#### 3.1 Study design

PARTNERS is a multi-country, multi-outbreak, open-label, adaptive platform randomised clinical trial evaluating investigational therapies for Filovirus Disease (FVD), including Ebola disease, Marburg disease, and unspecified and emergent filovirus diseases.[1] The treatment comparisons included are determined by expert consultations convened by WHO.[2] The trial uses a factorial randomisation design, permitting simultaneous evaluation of multiple therapeutic domains. Eligible participants may undergo up to three independent randomisations according to treatment availability and eligibility criteria:

1. Monoclonal antibody domain (targeted monoclonal antibody/cocktail vs supportive care without investigational treatment)
2. Small-molecule antiviral domain (small molecule antiviral vs supportive care without investigational treatment)
3. Host-directed therapy domain (host directed therapy vs supportive care without investigational treatment); this arm is initially open only for patients with Ebola Zaire Virus (EBOV) infection.

Within each domain, participants are randomised in a 1:1 ratio between usual care plus the investigational treatment and usual care without the investigational treatment, unless there are two investigational treatments being evaluated concurrently within a domain, in which case participants are randomised in a 1:1:1 ratio (subject to drug availability and suitability). Comparisons are conducted independently, allowing efficient evaluation of multiple therapeutic strategies while preserving unbiased estimation of treatment effects.

The platform design permits addition, removal, suspension or continuation of treatment comparisons over time, including continuation across multiple outbreaks where uncertainty regarding treatment effects remains.

The factorial randomisation structure is used to improve trial efficiency by permitting simultaneous evaluation of multiple therapeutic domains. Such efficiency is essential because of the context of this trial, which is being conducted in a very hazardous environment where risks to local trial staff are substantial and each outbreak is of initially unknown scale so rapid, reliable information is critical. The primary inferential framework, however, is comparison-specific. For each therapeutic domain, efficacy and safety will be evaluated according to randomised allocation within that domain.

Participants may contribute to more than one treatment comparison if randomised within multiple domains. Randomisation in other domains does not alter eligibility for a comparison and will be accounted for in the statistical models as prespecified covariates.

#### 3.2 Study objectives

The primary objective is to assess the effect of each investigational treatment on all-cause mortality within 28 days of randomisation. Secondary objectives include assessment of effects on viral clearance, viral load, progression of organ dysfunction and safety outcomes. Pregnancy and foetal outcomes will also be recorded and reported.

Additional exploratory objectives include assessment of treatment effects within clinically relevant participant subgroups and investigation of potential interactions between simultaneously randomised treatment domains.

### 4 Definitions for efficacy and safety endpoints

#### 4.1 Estimands

For the primary outcome of all-cause mortality within 28 days[*], the estimand of interest for each investigational treatment is the odds ratio for death within 28 days comparing participants allocated to the usual care plus the investigational treatment with participants allocated to usual care without the investigational treatment, conditional on the prespecified baseline prognostic characteristics and allocations within other treatment domains (as specified in Section 7.3). The comparison will be restricted to participants eligible for randomisation to the treatment of interest and will pool across allocations within the other treatment domains. The estimand follows a treatment-policy strategy with respect to treatment discontinuation, non-adherence, receipt of concomitant therapies, and other post-randomisation events, such that participants are analysed according to their randomised allocation irrespective of subsequent treatment received.

For all other outcomes, the estimand of interest will similarly correspond to the “treatment policy” estimand.[3]

#### 4.2 Hypotheses

For each treatment domain, the null hypothesis for the primary estimand is that allocation to the investigational treatment has no effect on the odds of all-cause mortality within 28 days compared with allocation to usual care without the investigational treatment, among participants randomised within the corresponding treatment domain. The alternative hypothesis is that allocation to the investigational treatment changes the odds of 28-day mortality. Primary hypothesis tests will be conducted separately for each treatment domain using the corresponding domain-specific estimand. Statistical inference for the primary outcome will be based on two-sided tests and two-sided nominal 95% confidence intervals.

#### 4.3 Primary efficacy assessment

Within each treatment domain, the primary efficacy assessment will involve intention-to-treat comparisons of 28-day all-cause mortality, comparing participants allocated the investigational treatment with participants allocated to usual care without the investigational treatment, pooling across allocations within the other treatment domains. This corresponds to the standard estimation of main treatment effects in a factorial randomised trial.

#### 4.4 Treatment combination assessments

[*] The calendar date of randomisation is defined as study Day 1. Study day is calculated as the calendar date of the event or assessment minus the date of randomisation plus one. Unless otherwise specified, outcomes assessed within 28 days of randomisation include events occurring on study Days 1–28 inclusive.

To facilitate interpretation of treatment effects within the factorial design, outcomes will additionally be summarised according to the observed factorial treatment combinations. Depending on the domains active during a given outbreak, these combinations may include usual care alone, monoclonal antibody therapy alone, antiviral therapy alone, host-directed therapy alone, and combinations thereof. Formal treatment-by-treatment interaction analyses will be undertaken to assess whether treatments are synergistic (i.e. the effect of the combination is greater than the product of the individual treatment effects), antagonistic (i.e. the effect of the combination is less than the product of the individual treatment effects) or whether there is no evidence of such an interaction. In addition, if sufficient relevant information can be collected, comparisons of combination therapy versus one component alone will be conducted. Further information on the assessments of combination therapy are given in section 8.2.1).

#### 4.5 Secondary efficacy assessment

Within each treatment domain, the secondary efficacy assessment of viral clearance will involve intention-to-treat comparisons of time (in days) to viral clearance within 28 days, using a ranked composite outcome that accounts for deaths occurring within this period. Comparisons will be between participants allocated to the investigational treatment and participants allocated to usual care without the investigational treatment within the corresponding treatment domain, pooling across allocations within the other treatment domains.

##### 4.5.1 Definition of viral clearance

Documented viral clearance will be defined using results from study or routine clinical samples, as the first negative (i.e., below lower limit of quantification, <LLOQ) *Filovirus* RT-PCR test without a subsequent positive test result or subsequent in-study death within the 28-day assessment period. Assumed viral clearance will be defined for participants discharged alive within 28 days without documented viral clearance, for whom the date of discharge will be used as a proxy for the date of viral clearance, provided there is no subsequent positive RT-PCR result or subsequent in-study death within the assessment period.

##### 4.5.2 Ranking of outcomes for the assessment of viral clearance

For the assessment of treatment effects on viral clearance, participants will be ranked according to the following hierarchy, from most to least favourable outcome:

- Participants who are alive at the end of study Day 28 and achieve documented or assumed viral clearance within 28 days, with earlier clearance ranked more favourably than later clearance.
- Participants who are alive at the end of study Day 28 without documented or assumed viral clearance, all of whom will receive the same rank.
- Participants who die on or before the end of study Day 28, irrespective of their RT-PCR results or discharge status, with earlier deaths ranked less favourably than later deaths.

This approach is intended to reflect the overall clinical and virological course following randomisation. Because death represents a clinically less favourable outcome than delayed or absent viral clearance, deaths occurring within 28 days are incorporated into the ranking rather than treated as censored observations. Accordingly, the treatment comparison reflects differences in both survival and viral clearance and should not be interpreted solely as an effect on virological clearance among survivors.

#### 4.6 Other efficacy assessments

Within each treatment domain, other efficacy assessments will involve intention-to-treat analyses of the effects of each investigational treatment versus no investigational treatment on:

- Viral load (measured by cycle threshold), measured from blood samples taken after randomization.
- Progression of organ dysfunction
  - Kidney dysfunction defined as peak creatinine ≥354 μmol/L or use of dialysis after randomization (excluding participants with creatinine ≥354 μmol/L at baseline)
  - Liver dysfunction defined as peak ALT or AST >10x ULN after randomization (excluding participants with ALT or AST >10x ULN at baseline)
- The primary outcome (all-cause mortality within 28 days) and the secondary outcome (viral clearance) in sub-categories of patient based on randomisation values of:
  - Type of disease (Marburg, Ebola)
  - Virus strain (MARV, RAVV, EBOV, BDV, SUDV, other/unknown)
  - Age (<5, ≥5 to <16; ≥16 to <45, ≥45 years)
  - Sex (male, female)
  - *Filovirus* nucleoprotein cycle-threshold (Ct) value using semi-quantitative RT-PCR from the latest test conducted prior to randomisation (≤22, >22).
  - Number of days since symptom onset (≤5, >5)
  - *Filovirus* vaccination status (yes, no, unknown)
  - *Post-exposure prophylaxis status* (yes and agents known, yes and agents unknown, unknown post-prophylaxis status, definitely did not receive post-exposure prophylaxis)
  - Allocation within other active or completed treatment domains

#### 4.7 Further exploratory assessments

Within each treatment domain, further exploratory assessments of the primary and secondary outcomes will involve intention-to-treat analyses of the effects of each investigational treatment compared with no investigational treatment across patient subgroups defined by disease severity at the time of randomisation, based on one or more of the following criteria:

a) Extent of physiological disturbance at the time of enrolment (qSOFA score[4] in adults (0-1, 2 or more); or PEWS score[5] in children (0-2, 3 or more).

b) Evidence of kidney dysfunction at the time of enrolment (creatinine >150 umol/L vs not)

c) Evidence of liver dysfunction at the time of enrolment (aspartate transaminase or alanine transaminase >5 times the upper limit of normal, vs not).

If there is more than one investigational treatment in a domain, the Steering Committee will determine (based on blinded data alone) whether there is sufficient information to support a meaningful comparison (i.e. with sufficient statistical sensitivity) of investigational treatments. This decision will be documented in Steering Committee minutes (or written communication between the chair and the Chief Investigator) before the committee and Chief Investigator review any unblinded data on the individual investigational treatment comparisons with usual care alone.

#### 4.8 Clinical safety assessments

Within each treatment domain, the primary safety assessments will include intention-to-treat analyses of the effects of usual care plus investigational treatment compared with usual care without investigational treatment on:

a) Adverse Events of Special Interest (AESIs; e.g. infusion-related reactions).
b) Serious Adverse Events that are not considered to be due to the underlying Filovirus infection.
c) Serious (per standard regulatory definition) events that are considered with reasonable probability to be related to one of the study medications (i.e. Suspected Serious Adverse Reactions, which includes Suspected Unexpected Serious Reactions [SUSARs]).

Pregnancy and foetal outcomes will also be recorded wherever possible to the end of the pregnancy.

### 5 Analysis sets for efficacy and safety analyses

The main treatment comparisons will include all participants randomised to that comparison, irrespective of whether they received some, none, or all of their allocated treatment (i.e. these comparisons will be based on “intention-to-treat” analyses). However, sensitivity analyses of the safety outcomes (see section 7.7) will include additional analyses among only those participants who actually received at least one dose of the active treatment compared with those who did not.

### 6 Ascertainment and adjudication of study endpoints

#### 6.1 Ascertainment of information

Follow-up for the primary outcome of all-cause mortality will continue until the end of study Day 28, or death, whichever occurs first. Vital status after discharge will be ascertained whenever feasible from follow-up contact, or other available sources. If vital status at the end of study Day 28 cannot be ascertained despite reasonable attempts, and in the absence of evidence to the contrary, participants discharged alive before the end of study Day 28 will be assumed alive at the end of study Day 28. The robustness of this assumption will be addressed in the prespecified missing-data sensitivity analyses. Pregnant women will be followed up to completion of pregnancy.

#### 6.2 Adjudication

Outcomes will be based on the data entered in the case-report forms.

### 7 Statistical methodology for efficacy and safety analyses

All analyses for reports, presentations and publications will be prepared by the Statistical Analysis Team. The purpose of this section is to describe the main statistical approaches to be used in the trial. Some technical details (e.g. exact cut points for subgroup analyses) will be defined by the Trial Steering Committee and Statistical Analysis Team once review of early blinded data becomes available, and will be made publicly available prior to any unblinding of effects of study treatments.

#### 7.1 Methods of analysis

The **primary efficacy assessment** will involve pairwise comparisons between the active ‘experimental’ and ‘reference’ arms as follows:

- Effect of monoclonal antibody: monoclonal vs. usual care without monoclonal.
- Effect of antiviral: antiviral vs. usual care without antiviral.
- Effect of host-directed therapy: host-directed therapy vs usual care without host-directed therapy.

Logistic regression adjusted for baseline levels of key prognostic factors (see section 7.3) will be used to estimate the conditional odds of 28-day mortality for each treatment group relative to its control (ie, the 28-day conditional odds ratio) and its 95% confidence interval. Statistical significance for the primary outcome at the final analysis will be assessed using the two-sided critical p-value determined in accordance with the procedure described in Section 7.4 and Appendix B. Logistic regression (based on vital status at the end of study Day 28, regardless of the time to death within this 28-day range) will be used in preference to Cox regression because the latter might give undue weight to the exact times of death of the very poor-prognosis patients (thereby giving inadequate weight to the death or survival of the better-prognosis patients). However, for illustrative purposes, Kaplan-Meier plots showing the pattern of survival over the first 28 days will also be created, both overall and within prognostic categories. For participants discharged before day 28, available post-discharge follow-up information will be used where available. In the absence of evidence to the contrary, participants discharged alive before the end of study Day 28 will be assumed alive at the end of study Day 28.

The primary analysis estimates the average treatment effect of each treatment across allocations within other active treatment domains and corresponds to the standard analysis of a factorial randomised trial. The efficiency and interpretability of the factorial analyses depend on the absence of large interactions between simultaneously randomised treatments. Accordingly, treatment-by-treatment interaction analyses and treatment-combination-specific summaries will be reported for all primary and secondary efficacy outcomes. These analyses will be used to assist interpretation of the factorial main-effect estimates where appropriate. However, analyses of specific treatment-by-treatment interactions will be considered supportive rather than primary.

For the **secondary efficacy assessment,** the effects of each treatment on viral clearance within 28 days, as defined in Section 4.5, will be tested using the Wilcoxon rank-sum test. The study will collect viremia data at baseline and, where possible, approximately days 3, 5, and 10. In routine outbreak management, discharge from inpatient care generally requires clinical recovery and fulfilment of local discharge criteria, which commonly include evidence of virological improvement. Accordingly, in the uncommon circumstance that a participant is discharged without documented viral clearance, the date of discharge will be used as a proxy for viral clearance, as specified in section 4.5. The frequency of such occurrences will be reported by treatment allocation.

The Wilcoxon rank-sum test has been prespecified because it provides a non-parametric comparison of the overall distribution of this composite endpoint without requiring assumptions regarding the underlying distribution of times to clearance. In this ranking, death within 28 days is considered less favourable than any observed viral clearance, with earlier deaths assigned less favourable ranks than later deaths. The resulting treatment comparison therefore reflects differences in both survival and viral clearance and should not be interpreted solely as an effect on virological clearance among survivors.

To aid interpretation, supplementary descriptive analyses will summarise the proportions of participants who die within 28 days, are alive at the end of study Day 28 with documented viral clearance, are alive at the end of study Day 28 with viral clearance inferred from discharge, or are alive at the end of study Day 28 without documented or assumed viral clearance. To further aid interpretation, the win difference will be derived from the Wilcoxon rank-sum statistic, with its associated Wald 95% confidence interval calculated using a nonparametric U-statistic variance estimator. The win difference is defined as the probability that a randomly selected participant allocated active treatment has a more favourable outcome than a randomly selected participant allocated control, minus the probability of a less favourable outcome.

For the efficacy assessment of viral load, linear mixed model repeated measures (MMRM) analyses will be conducted to estimate the mean viral load values by treatment allocation at each follow-up time point (days 3, 5, and 10), as well as a trial-averaged difference in mean follow-up levels between the randomised treatment groups. These MMRM models will adjust for the baseline viral load value (categorised as RT-PCR Ct ≤22 vs >22) as well as other baseline characteristics (see section 7.3) and will assume an unstructured covariance matrix. Logistic regression, adjusted for baseline levels of key prognostic factors (see section 7.3), will also be used to estimate the conditional odds of progression of organ dysfunction (kidney or liver dysfunction as defined in section 4.6) for each treatment vs its control, among participants without such kidney or liver dysfunction respectively at recruitment. Participants without documented kidney or liver dysfunction at recruitment will be assumed to be at risk of the respective outcome.

#### 7.2 Management of control groups

Since not all treatments may be available or suitable for all patients, for each treatment-domain comparison those in the ‘no investigational treatment’ arm will only be included in a given comparison if, at the point of their randomisation, they could alternatively have been randomised to the active treatment of interest (i.e. the active treatment was available at the time and it was not indicated or contra-indicated). The same applies to any further treatment comparisons that may be added at a later stage; they will be compared only to those patients recruited concurrently. Accordingly, treatment effects are estimated among participants who were eligible for and had access to the relevant comparison at randomisation.

##### 7.2.1 Combination therapy considerations

If the benefit of one investigational therapy is declared earlier than that of other concomitantly randomized therapies, the successful therapy may become part of standard supportive care. The main question of interest will then concern the added benefit of investigational therapies in combination with the new standard supportive care, compared with the new standard supportive care alone. Data from previous randomization phases of the trial that address this new main question will contribute to this assessment using a two-stage fixed-effect meta-analysis of log odds ratios. A chi-square test for heterogeneity will be conducted to assess heterogeneity in treatment effects across randomization phases. In the absence of evidence of heterogeneity, the pooled overall result will be used for the efficacy assessment.

#### 7.3 Adjustment for baseline characteristics

The logistic and MMRM regression analyses described in section 7.1 will adjust for important prognostic markers recorded at baseline (age: [<5, ≥5 to <16; ≥16 to <45, ≥45 years], RT-PCR

Ct value [≤22 Ct vs >22 Ct], time since symptom onset [≤5, >5 days], country of recruitment, and virus type), as well as allocations within other active treatment domains).

This adjustment provides a safeguard against the impact that any chance imbalances in prognostic characteristics between randomised groups may have. In addition, even if there were no such imbalances, adjustment for baseline characteristics can increase statistical power by accounting for differences in prognosis between participants. If complete or quasi-complete separation occurs, alternative estimation methods that accommodate separation, such as Firth’s penalised logistic regression, may be used instead of conventional logistic regression. Completely empty covariate categories will be excluded from the model.

#### 7.4 Multiplicity adjustments

The primary objective of the platform is to evaluate the effect of each investigational treatment separately. Because each treatment domain addresses a separate treatment comparison and separate regulatory question, no formal multiplicity adjustment is planned across treatment domains. Interpretation of statistical evidence will consider the platform context and the totality of evidence, including consistency across outbreaks and treatment combinations.

For each treatment comparison, the critical p-value used in the final analysis of the primary outcome will be adjusted to account for the number and timing of unblinded interim efficacy analyses reviewed by the DMC. This adjustment will be based on the actual information fractions at each interim analysis, rather than assuming equally spaced analyses, and will be calculated to preserve an overall two-sided type I error rate of 5%. The method of calculation is described in Appendix B.

#### 7.5 Subgroup analyses and tests for heterogeneity or trend

Pre-specified subgroup analyses of the effects on the primary and secondary outcome will be conducted for each part of the main randomisation. For the primary outcome, subgroup-specific treatment effects will be estimated using a single logistic regression model fitted to all participants in the relevant treatment comparison, including interaction terms between treatment allocation and the subgroup-defining characteristic, and adjusting for the same covariates as in the primary analysis (Section 7.3). Tests for heterogeneity (or, for age, tests for linear trend using ordinal scores of 1, 2, 3 and 4 assigned to the age groups <5, ≥5 to <16, ≥16 to <45 and ≥45 years, respectively) will be conducted to assess whether there is any good evidence that the effects in particular subgroups differ materially from the overall effect seen in all patients combined. When a number of different subgroups are considered, chance alone may lead to there being no apparent effect in several subgroups in which the effect of treatment really is about the same as is observed overall. In such circumstances, “lack of direct evidence of benefit” is not good “evidence of lack of benefit”, and clearly significant overall results would provide strong indirect evidence of benefit in some small subgroups where the results, considered in isolation, are not conventionally significant (or, even, perhaps, slightly adverse).[6,7] Hence, unless the proportional effect in some specific subcategory is clearly different from that observed overall, the effect in that subcategory is likely to be best estimated indirectly by applying the proportional effect observed among all patients in the trial to the absolute risk of the event observed among control patients in that category.[8]

#### 7.6 Handling of missing and incomplete data

The study protocol and procedures have been designed to minimize loss to follow-up, with the primary outcome requiring ascertainment only of vital status at the end of study Day 28. However, should there be any missing data in the primary or secondary outcome, sensitivity analyses (see section 7.7) will be conducted to investigate the impact on the primary and secondary outcomes of plausible assumptions about the nature of any missing outcome data, including best-case and worst-case assumptions and, where appropriate, ‘tipping point’ and multiple-imputation approaches. In the best-case scenario imputation, participants with missing outcome data in the investigational therapy group will be assumed to be alive at Day 28 for the 28-day mortality outcome and to have achieved viral clearance on Day 1 for the viral clearance outcome. Participants with missing outcome data in the usual care group will be assumed to have died on Day 1 for both outcomes. In the worst-case scenario imputation, these assumptions will be reversed, with participants with missing outcome data in the investigational therapy group assigned the worst outcome and those in the usual care group assigned the best outcome. Where components of the secondary outcome are known, imputation of missing components will be consistent with the available outcome information.

Any missing baseline data used for adjustment will be imputed with the median category (or most frequent category for non-ordinal categorical variables) in the overall population included in the relevant treatment-domain comparison. The adjusted MMRM will accommodate missing viral load data under the MAR assumption. An additional viral load analysis will be performed under an MNAR assumption using a reference-based pattern-mixture model with a ‘copy reference’ approach. Where appropriate, multiple imputation models will include the same prognostic variables described in Section 7.3 to generate 50 imputed datasets. Each imputed dataset will be analysed using the relevant prespecified analysis model, and the resulting effect estimates and standard errors will be combined using Rubin's rules.

#### 7.7 Sensitivity analyses

Sensitivity analyses will include:

(i) The validity of the estimated statistical significance of the effects of each treatment on the primary and secondary outcomes (as estimated by the main pre-specified analysis) will be assessed through examination of the re-randomisation distributions of the corresponding test statistics (i.e., re-randomisation tests will be performed).

(ii) Assessment of the impact of alternative assumptions regarding incomplete follow-up on the estimated treatment effect and its statistical significance (e.g. through tipping-point analyses).

(iii) For the safety outcomes (see section 4.8), additional analyses will be performed to compare the effects of each treatment among only those participants who actually received at least one dose of the active treatment compared with those who did not.

(iv) Analysis of the secondary endpoint excluding participants for whom the date of discharge was used as a proxy for the date of viral clearance.

### 8 Planned interim analysis

Emerging evidence on the safety and efficacy of each treatment (including unblinded interim analyses of relevant study data) will be reviewed periodically by the independent Data Monitoring Committee (DMC), whose primary responsibility is to provide an overview of the safety of participants in the trial. The DMC will independently evaluate these analyses and any other information considered relevant. The DMC will determine if, in their view, the randomised comparisons in the study have provided evidence on mortality that is strong enough (with a range of uncertainty around the results that is narrow enough) to affect national and global treatment strategies. The DMC will also immediately advise the Steering Committee if clear evidence emerges of hazards that seem likely to outweigh potential benefits. Planned interim analyses will normally occur after every 100 patient enrolments overall across domains. Although interim analyses will generally be scheduled according to overall recruitment, the statistical information available at each interim analysis will be determined separately for each treatment comparison to inform alpha spending calculations (see Section 12). Statistical information will be defined as the inverse of the estimated variance of the log odds ratio for the primary outcome, obtained from the prespecified adjusted logistic regression analysis. Of note, some participants will not be randomized to domains if not eligible for the investigational therapy or if there are temporary interruptions in the availability of an investigational therapy. After the first 500 participants randomized >99% of participants are entering both domains of the trial. Further details of the roles and responsibilities of the DMC will be described in a Data Monitoring Committee Charter.

#### 8.1 Guidelines for early stopping or modification of the trial

**For hazard:** The DMC is expected to advise the Steering Committee if clear and consistent evidence emerges (either overall or in a particular subgroup of patients) of an adverse effect on all-cause mortality of at least 2 standard errors (unless there are some mitigating circumstances, such as small numbers of deaths or inconsistent results across subgroups) or if, in the view of the DMC, there is other compelling evidence of hazard that seems likely to outweigh any potential benefit.

**For benefit**: The DMC will advise the TSC if, in its view, the randomised comparisons in the study provide “proof beyond reasonable doubt” that one of the study treatments reduces the primary outcome of mortality. In making this determination, the DMC would be expected to consider both the results for the overall population and for important subgroups of patients (see section 7.5). Appropriate criteria of proof beyond reasonable doubt cannot be specified precisely, but in general a benefit of at least 3 standard errors (based on the Haybittle-Peto rule) in an interim analysis on the primary outcome would be needed to justify halting the study prematurely for efficacy.[6] In addition, clear evidence (e.g. $2P<0.01$) of benefit should be present in subgroups defined by the factorial randomised allocation. This approach has the practical advantage that the number of interim analyses has a negligible impact on the final significance level at which the primary outcome is tested (that is, virtually no “alpha” will be spent). For example, if interim analyses were performed after approximately 20%, 40%, 60% and 80% of the information available at the final analysis had accrued, application of the Haybittle-Peto stopping rule (using a 3-standard-error efficacy boundary) would, provided the trial was not stopped at any of the four interim analyses, require only a minimal adjustment to the final analysis, with statistical significance declared at a two-sided P-value of 0.04658.[6] Even if interim analyses were performed more frequently, after every 10% of the information had accrued, the corresponding two-sided significance level at the final analysis would still be only slightly reduced, to 0.04326. If, in the view of the DMC, the evidence is not sufficiently convincing to affect national and global treatment strategies, then it would not be expected to recommend stopping the trial for efficacy.

**For futility:** No formal futility stopping guidelines are specified. However, the DMC will review the accumulating evidence to assess whether, for each treatment, the trial is likely to be capable of demonstrating a clinically important benefit if continued as planned. Such assessments will include considerations of the observed mortality rates, the evolving epidemiological situation, the size and precision of the currently estimated treatment effects, conditional power analyses, and whether there is specific interest in the combination of the treatment with any other ongoing comparisons. If conditional power analyses are used, a non-binding threshold of 20% would be recommended to the DMC. The conditional power will be calculated using the current blinded primary outcome event rate, assuming a range of plausible proportional reductions in mortality (e.g. 20-40%), and a two-sided significance level of 0.05. Any recommendation to modify or stop the trial on grounds of futility would be based on the DMC's overall judgement of the available evidence rather than any pre-specified statistical criterion.

#### 8.2 Blinded reassessment of sample size

The larger the number randomised, the more accurate and informative the results will be and, over time, the more potential treatments can be assessed. However, it is not possible to specify a single fixed sample size for the trial because baseline mortality is expected to vary substantially between outbreaks, virus species, geographical locations and over time.

The TSC will regularly review the target sample size for a given comparison using only blinded data (i.e. data from all participants in that comparison combined). They will consider this along with information on the phase of the epidemic, feasibility of implementing the treatment in question, whether there is interest in the effects of combining this treatment with another trial treatment, and other available data on the treatment (e.g. other trials or preclinical data) to determine an effect size that would be worthwhile to detect. For the avoidance of doubt, the DMC will have no role in determining the target sample size.

**Table 1** provides illustrative sample-size requirements for a range of theoretical control mortality rates and treatment effects. These calculations assume equal allocation between treatment groups and are presented to illustrate the sensitivity of the required sample size to the underlying event rate and target treatment effect. They are not intended to define fixed recruitment targets for the platform.

**Table 1: Example sample size calculations for particular control mortality rates and treatment effect sizes**

| Example population | 28-day mortality, % | | Relative reduction in: | | Sample size needed to detect treatment effect with | |
|---|---|---|---|---|---|---|
| | **Control group** | **Active treatment group** | **Risk of death** | **Odds of death** | **80% power at 2p=0.05** | **90% power at 2p=0.01** |
| Intermediate risk population (see protocol) | 50% | 33.3% | 33% | 50% | 266 | 504 |
| | 50% | 37.5% | 25% | 40% | 487 | 923 |
| Very high risk population | 80% | 65% | 19% | 54% | 270 | 513 |
| Lower risk population | 35% | 20% | 43% | 54% | 270 | 513 |

Because mortality rates may vary substantially across outbreaks, virus types, locations and over time, blinded reviews of aggregate outcome rates will be undertaken periodically during the trial.

For example, in the Bundibugyo outbreak in the Democratic Republic of Congo in 2026 the 28-day mortality was about 20% for patients being treated in Ebola Treatment Units. Assuming an overall mortality rate of 20% across randomised groups, randomisation of approximately 1500 patients would provide 90% power (at 2p=0.01) to detect a one-third reduction (from

24% to 16%) and over 80% power (at 2p=0.05) to detect a smaller but still worthwhile reduction of one-quarter.

These reviews will be conducted without access to comparative treatment-effect information and will use pooled outcome data across randomised groups. Blinded reviews will normally occur after approximately every 100 participants have been randomised within a treatment comparison, although the exact timing may vary according to recruitment patterns and operational considerations.

The purpose of these reviews is to assess whether the assumptions used in the original sample-size calculations remain appropriate. In particular, the observed aggregate event rate will be compared with the assumptions underlying the current recruitment target. Where substantial discrepancies are observed, the Trial Steering Committee may revise the target sample size for an ongoing treatment comparison. Any revised recruitment target will be determined using the observed blinded aggregate event rate together with the originally specified target treatment effect and power.

Any modification of sample-size targets will be documented in Steering Committee minutes prior to any unblinding of treatment-effect estimates. Because reassessments will be based solely on blinded aggregate outcome information and will not utilise comparative treatment-effect data, they will not affect the validity of the planned statistical analyses or interpretation of trial results.

##### 8.2.1 Sample size considerations for combination therapy

The PARTNERS trial is designed as a factorial trial, where each treatment is compared with usual care alone. It is anticipated that, during the trial, one of the comparisons will be stopped before the others, either because of a DMC recommendation or the TSC determine that a sufficient number of patients have been recruited. (Note: the target sample size is likely to differ for different comparisons because of the reasons described above – table 1).

If the treatment is effective, then it would be expected to become part of usual care for future patients, including future patients recruited into the PARTNERS trial. If there is particular interest in the combination of the new usual care treatment with an ongoing comparison, then the TSC will consider how many patients should be recruited into the ongoing comparison to ensure that this hypothesis is tested reliably. This will likely require an increase in the target sample size, given that the event rate would be expected to be lower in the future (because an effective treatment has been implemented) and a sufficient number of participants receiving the combination (either as part of the original factorial design or with one component as usual care) will be required.

### 9 Additional assessments requested by regulatory agencies

Additional efficacy assessments requested by regulatory agencies will address the effect of combination therapies. In the initial phase of the trial, these assessments will take place under the following scenarios:

(i) If the benefit of each investigational therapy alone is declared at similar times, the effects of combination therapy against standard supportive care alone and monotherapy alone against standard supportive care alone will subsequently be assessed using a hierarchical testing approach. Statistical testing of the combination therapy comparison will take place only if the benefit of each investigational therapy has been declared, whereas statistical testing of monotherapy will take place only if benefit of the relevant investigational therapy has been declared at the domain level.

(ii) In the more likely scenario in which the benefit of one investigational therapy is declared earlier than that of other concomitantly randomized therapies, the successful therapy may become part of standard supportive care. The main question of interest will then concern the added benefit of investigational therapies in combination with the new standard supportive care. Subsequent efficacy assessment of combination therapy under this scenario is described in Section 7.2.1.

### 11 Appendix A: Details of randomisation algorithm

When randomising, there is the possibility of chance imbalances in key baseline prognostic factors. These could impact the study results. To reduce this risk, randomisation will, wherever possible, be performed with minimisation. For each randomised treatment, the minimised randomisation algorithm allocates participants to the intervention arm or the control arm (supportive care without investigational treatment). The participant is allocated to the treatment arm with the lower minimisation score, with a probability of 0.9 (i.e. this occurs for 90% of randomisations). For the other 10% of randomisations, or in the event of a tie (i.e. minimization scores are equal), treatment is allocated randomly with a probability of 0.5.

The minimisation score is calculated based on the following categories:

- Age at randomisation: (<5, ≥5 to <16; ≥16 to <45, ≥45 years)
- Viral load at randomisation (measured by cycle threshold) (≤22 Ct, >22 Ct)
- Country of recruitment

### 12 Appendix B: Critical p-values for final analyses

The table below illustrates the critical p-values for equally spaced interim analyses. In practice, the critical p-value will be calculated separately for each treatment comparison using the actual information fractions at each interim analysis, with statistical information defined as the inverse variance of the estimated log odds ratio. Information fractions will be calculated relative to the statistical information available at the final analysis.

| Number of interim analyses *before* the final analysis (assume equally spaced) | Total 1-sided alpha 'spent' by interim analyses (with $\lvert Z\rvert=3$ threshold for early stop for benefit) | 2-sided significance level used at the final analysis (to preserve overall alpha at 5%) |
| --- | --- | --- |
| 3 | 0.00337 | 0.0474 |
| 4 | 0.00413 | 0.04658 |
| 5 | 0.00479 | 0.04582 |
| 6 | 0.00537 | 0.04512 |
| 7 | 0.00589 | 0.04446 |
| 8 | 0.00636 | 0.04384 |
| 9 | 0.00678 | 0.04326 |
| 10 | 0.00718 | 0.0427 |

docusign

#### Certificate Of Completion

Envelope Id: CBCE58A7-BCA7-8F66-8091-E1A656764388
Status: Completed
Subject: Complete with Docusign: PARTNERS SAP V3.2 2026-12-21.pdf
Monitoring type:
Source Envelope:

Document Pages: 20
Certificate Pages: 5
AutoNav: Enabled
EnvelopeId Stamping: Disabled
Time Zone: (UTC) Dublin, Edinburgh, Lisbon, London

Signatures: 4
Initials: 0

Envelope Originator:
Richard Haynes
Richard Doll Building, Old Road Campus
Roosevelt Drive
Oxford, OX3 7LF
richard.haynes@ndph.ox.ac.uk
IP Address: 2a06:5904:3806:

#### Record Tracking

| | | |
|---|---|---|
| Status: Original<br>24-Dec-2026 \| 09:23 | Holder: Richard Haynes<br>richard.haynes@ndph.ox.ac.uk | Location: DocuSign |

| Signer Events | Signature | Timestamp |
|---|---|---|
| Amanda Rojek<br>amanda.rojek@ndm.ox.ac.uk<br>Security Level: Email, Account Authentication (Required), Logged in | Signed by:<br>Amanda Rojek<br>Signer Name: Amanda Rojek<br>Signing Reason: I approve this document<br>Signing Time: 24-Dec-2026 \| 11:18:28 GMT<br>D406D52478AB456BB0BE459A14A575C0 | Sent: 24-Dec-2026 \| 09:28<br>Viewed: 24-Dec-2026 \| 11:16<br>Signed: 24-Dec-2026 \| 11:18 |
| | Signature Adoption: Pre-selected Style<br>Signature ID:<br>D406D524-78AB-456B-B0BE-459A14A575C0<br>Using IP Address: 58.161.90.198<br>Signed using mobile<br>With Signing Authentication via Docusign password<br>With Signing Reasons (on each tab):<br>I approve this document | |
| **Electronic Record and Signature Disclosure:**<br>Accepted: 09-Jun-2026 \| 09:54<br>ID: 5a35cb16-4f7b-4128-81b8-b5e847f932fd | | |
| Bruno da Costa<br>bruno.dacosta@ndph.ox.ac.uk<br>Security Level: Email, Account Authentication (Required), Logged in | Signed by:<br>Bruno da Costa<br>Signer Name: Bruno da Costa<br>Signing Reason: I approve this document<br>Signing Time: 24-Dec-2026 \| 02:04:49 PST<br>1C26965E7C1C494CA34091FAC29CB54D | Sent: 24-Dec-2026 \| 09:28<br>Viewed: 24-Dec-2026 \| 10:04<br>Signed: 24-Dec-2026 \| 10:05 |
| | Signature Adoption: Pre-selected Style<br>Signature ID:<br>1C26965E-7C1C-494C-A340-91FAC29CB54D<br>Using IP Address: 163.1.206.129<br><br>With Signing Authentication via Docusign password<br>With Signing Reasons (on each tab):<br>I approve this document | |
| **Electronic Record and Signature Disclosure:**<br>Accepted: 24-Dec-2026 \| 10:04<br>ID: 1a1c6602-0b2e-4c42-bae8-0d1e6c38423c | | |

| Signer Events | Signature | Timestamp |
| --- | --- | --- |
| Peter Horby<br>peter.horby@ndm.ox.ac.uk<br>Security Level: Email, Account Authentication (Required), Logged in | Signed by:<br>Peter Horby<br>Signer Name: Peter Horby<br>Signing Reason: I approve this document<br>Signing Time: 24-Dec-2026 \| 11:06:54 GMT<br>30C54CC9FF3A4FB79B7818E1A84FC6F3 | Sent: 24-Dec-2026 \| 09:28<br>Viewed: 24-Dec-2026 \| 11:06<br>Signed: 24-Dec-2026 \| 11:07 |
| | Signature Adoption: Pre-selected Style<br>Signature ID:<br>30C54CC9-FF3A-4FB7-9B78-18E1A84FC6F3<br>Using IP Address: 195.180.33.175 | |
| | With Signing Authentication via Docusign password<br>With Signing Reasons (on each tab):<br>I approve this document | |
| **Electronic Record and Signature Disclosure:**<br>Accepted: 24-Dec-2026 \| 11:06<br>ID: 607297b3-d7e4-43fa-9baf-b07073a4e51a | | |
| Richard Haynes<br>richard.haynes@ndph.ox.ac.uk<br>Security Level: Email, Account Authentication (Required), Logged in | Signed by:<br>Richard Haynes<br>Signer Name: Richard Haynes<br>Signing Reason: I approve this document<br>Signing Time: 24-Dec-2026 \| 09:29:06 GMT<br>F7C93CAA71FB4462BC6127C4D44F4707 | Sent: 24-Dec-2026 \| 09:28<br>Viewed: 24-Dec-2026 \| 09:28<br>Signed: 24-Dec-2026 \| 09:29 |
| | Signature Adoption: Pre-selected Style<br>Signature ID:<br>F7C93CAA-71FB-4462-BC61-27C4D44F4707<br>Using IP Address: 151.231.128.203 | |
| | With Signing Authentication via Docusign password<br>With Signing Reasons (on each tab):<br>I approve this document | |
| **Electronic Record and Signature Disclosure:**<br>Accepted: 09-Jun-2026 \| 08:13<br>ID: 40d23e11-1167-47e1-a86d-b5421299af29 | | |

| In Person Signer Events | Signature | Timestamp |
| --- | --- | --- |

| Editor Delivery Events | Status | Timestamp |
| --- | --- | --- |

| Agent Delivery Events | Status | Timestamp |
| --- | --- | --- |

| Intermediary Delivery Events | Status | Timestamp |
| --- | --- | --- |

| Certified Delivery Events | Status | Timestamp |
| --- | --- | --- |

| Carbon Copy Events | Status | Timestamp |
| --- | --- | --- |

| Witness Events | Signature | Timestamp |
| --- | --- | --- |

| Notary Events | Signature | Timestamp |
| --- | --- | --- |

| Envelope Summary Events | Status | Timestamps |
| --- | --- | --- |
| Envelope Sent | Hashed/Encrypted | 24-Dec-2026 \| 09:28 |
| Certified Delivered | Security Checked | 24-Dec-2026 \| 09:28 |
| Signing Complete | Security Checked | 24-Dec-2026 \| 09:29 |
| Completed | Security Checked | 24-Dec-2026 \| 11:18 |

| Payment Events | Status | Timestamps |
| --- | --- | --- |
| **Electronic Record and Signature Disclosure** | | |

### ELECTRONIC RECORD AND SIGNATURE DISCLOSURE

From time to time, Oxford Population Health (CFR Nuffield Department (we, us or Company) may be required by law to provide to you certain written notices or disclosures. Described below are the terms and conditions for providing to you such notices and disclosures electronically through the DocuSign system. Please read the information below carefully and thoroughly, and if you can access this information electronically to your satisfaction and agree to this Electronic Record and Signature Disclosure (ERSD), please confirm your agreement by selecting the check-box next to ‘I agree to use electronic records and signatures’ before clicking ‘CONTINUE’ within the DocuSign system.

#### Getting paper copies

At any time, you may request from us a paper copy of any record provided or made available electronically to you by us. You will have the ability to download and print documents we send to you through the DocuSign system during and immediately after the signing session and, if you elect to create a DocuSign account, you may access the documents for a limited period of time (usually 30 days) after such documents are first sent to you. After such time, if you wish for us to send you paper copies of any such documents from our office to you, you will be charged a $0.00 per-page fee. You may request delivery of such paper copies from us by following the procedure described below.

#### Withdrawing your consent

If you decide to receive notices and disclosures from us electronically, you may at any time change your mind and tell us that thereafter you want to receive required notices and disclosures only in paper format. How you must inform us of your decision to receive future notices and disclosure in paper format and withdraw your consent to receive notices and disclosures electronically is described below.

#### Consequences of changing your mind

If you elect to receive required notices and disclosures only in paper format, it will slow the speed at which we can complete certain steps in transactions with you and delivering services to you because we will need first to send the required notices or disclosures to you in paper format, and then wait until we receive back from you your acknowledgment of your receipt of such paper notices or disclosures. Further, you will no longer be able to use the DocuSign system to receive required notices and consents electronically from us or to sign electronically documents from us.

#### All notices and disclosures will be sent to you electronically

Unless you tell us otherwise in accordance with the procedures described herein, we will provide electronically to you through the DocuSign system all required notices, disclosures, authorizations, acknowledgements, and other documents that are required to be provided or made available to you during the course of our relationship with you. To reduce the chance of you inadvertently not receiving any notice or disclosure, we prefer to provide all of the required notices and disclosures to you by the same method and to the same address that you have given us. Thus, you can receive all the disclosures and notices electronically or in paper format through the paper mail delivery system. If you do not agree with this process, please let us know as described below. Please also see the paragraph immediately above that describes the consequences of your electing not to receive delivery of the notices and disclosures electronically from us.

#### How to contact Oxford Population Health (CFR Nuffield Department:

You may contact us to let us know of your changes as to how we may contact you electronically, to request paper copies of certain information from us, and to withdraw your prior consent to receive notices and disclosures electronically as follows:
To contact us by email send messages to: youcef.mostefai@ndph.ox.ac.uk

#### To advise Oxford Population Health (CFR Nuffield Department of your new email address

To let us know of a change in your email address where we should send notices and disclosures electronically to you, you must send an email message to us at youcef.mostefai@ndph.ox.ac.uk and in the body of such request you must state: your previous email address, your new email address. We do not require any other information from you to change your email address

If you created a DocuSign account, you may update it with your new email address through your account preferences.

**To request paper copies from Oxford Population Health (CFR Nuffield Department**

To request delivery from us of paper copies of the notices and disclosures previously provided by us to you electronically, you must send us an email to youcef.mostefai@ndph.ox.ac.uk and in the body of such request you must state your email address, full name, mailing address, and telephone number. We will bill you for any fees at that time, if any.

**To withdraw your consent with Oxford Population Health (CFR Nuffield Department**

To inform us that you no longer wish to receive future notices and disclosures in electronic format you may:

i. decline to sign a document from within your signing session, and on the subsequent page, select the check-box indicating you wish to withdraw your consent, or you may;

ii. send us an email to youcef.mostefai@ndph.ox.ac.uk and in the body of such request you must state your email, full name, mailing address, and telephone number. We do not need any other information from you to withdraw consent. The consequences of your withdrawing consent for online documents will be that transactions may take a longer time to process.

**Required hardware and software**

The minimum system requirements for using the DocuSign system may change over time. The current system requirements are found here: https://support.docusign.com/guides/signer-guide-signing-system-requirements.

**Acknowledging your access and consent to receive and sign documents electronically**

To confirm to us that you can access this information electronically, which will be similar to other electronic notices and disclosures that we will provide to you, please confirm that you have read this ERSD, and (i) that you are able to print on paper or electronically save this ERSD for your future reference and access; or (ii) that you are able to email this ERSD to an email address where you will be able to print on paper or save it for your future reference and access. Further, if you consent to receiving notices and disclosures exclusively in electronic format as described herein, then select the check-box next to ‘I agree to use electronic records and signatures’ before clicking ‘CONTINUE’ within the DocuSign system.

By selecting the check-box next to ‘I agree to use electronic records and signatures’, you confirm that:

- You can access and read this Electronic Record and Signature Disclosure; and
- You can print on paper this Electronic Record and Signature Disclosure, or save or send this Electronic Record and Disclosure to a location where you can print it, for future reference and access; and
- Until or unless you notify Oxford Population Health (CFR Nuffield Department as described above, you consent to receive exclusively through electronic means all notices, disclosures, authorizations, acknowledgements, and other documents that are required to be provided or made available to you by Oxford Population Health (CFR Nuffield Department during the course of your relationship with Oxford Population Health (CFR Nuffield Department.
